# Beyond PM_2.5_ Mass: Cognitive Function a Decade After Midlife Exposure to Individual PM_2.5_ Components and Trace Elements

**DOI:** 10.64898/2026.11.25.26368983

**Authors:** Lina V. Dimitrov, Shifan Yan, Haomin Li, Ruby Hickman, Zhihao Jin, Stefanie Ebelt, Armistead G Russel, Yang Liu, W. Michael Caudle, Aliza P. Wingo, Allan I. Levey, James J. Lah, Thomas S. Wingo, Donghai Liang, Anke Hüls

**Affiliations:** Department of Epidemiology, Rollins School of Public Health, Emory University, Atlanta, GA, USA; Gangarosa Department of Environmental Health, Rollins School of Public Health, Emory University, Atlanta, GA, USA; Department of Environmental Health, Harvard T.H. Chan School of Public Health, Boston, MA 02115, USA; School of Civil and Environmental Engineering, Georgia Institute of Technology, Atlanta, GA, USA; Department of Psychiatry, University of California, Davis, Sacramento, CA, USA; Department of Neurology, School of Medicine, Emory University, Atlanta, GA, USA; Goizueta Alzheimer’s Disease Research Center, Emory University School of Medicine, Atlanta, GA, USA; Department of Neurology, University of California, Davis, Sacramento, CA, USA; Alzheimer’s Disease Research Center, University of California, Davis, Sacramento, CA, USA

## Abstract

Although fine particulate matter (PM_2.5_) has been linked to cognitive decline and dementia, the importance of midlife exposure and the specific PM_2.5_ components associated with poor cognitive function remain unclear. Among 2,049 cognitively normal adults with 4,337 repeated cognitive measures from the Emory Healthy Brain Study, we used environmental mixture methods to examine the associations between midlife exposure to the five major constituents that make up most of PM2.5 mass, as well as ten trace elements and global cognition (MoCA) and visual memory (RCFT Immediate Recall) 10 years after exposure. We used weighted quantile sum (WQS) regression and quantile g-computation (QGcomp) with quintiles to examine the total mixture effect and the contribution of each PM_2.5_ component, adjusting for age, sex, race, ethnicity, educational attainment, and neighborhood socioeconomic status. The PM_2.5_ mixture was associated with worse visual memory performance based on both the WQS model (β:-0.06; 95% confidence interval [CI]: -0.09, -0.04) and the QGcomp model (ψ:-0.06; 95% CI: - 0.09, -0.02). Top component drivers across models were sulfate, calcium, copper, lead, and vanadium. WQS also indicated a modest association (β:-0.03; 95% CI: -0.05, -0.01) between midlife PM_2.5_ exposure and global cognition, with sulfate, potassium, silicon, and vanadium as top drivers, but QGcomp did not confirm this association (ψ:-0.002; 95% CI:-0.04, 0.03). These findings suggest that midlife PM_2.5_ exposure is associated with visual memory and highlight specific PM_2.5_ components that may contribute disproportionately to this association.

## Introduction

Dementia is a debilitating neurodegenerative illness that affects about 57 million people worldwide today^1^ and is projected to impact the lives of around 150 million people by 2050.^2^ The most common cause of dementia, Alzheimer’s disease (AD), contributes to 60-70% of dementia cases^1^ and typically begins with underlying neuropathological changes whose cardinal symptom is episodic memory impairment.^3,4^ Episodic memory, the ability to encode and later retrieve specific experiences and the context in which they occurred, can be assessed using both verbal and visual material.^5^ While AD is typically diagnosed well into the course of the disease, recent studies have shown that deficits in episodic visual memory performance may be among the earliest clinically detectable signs of underlying neuropathological AD progression.^6^

The recent Lancet Commission on Dementia has suggested that almost half of dementia cases, including those caused by AD, could be prevented by addressing modifiable risk factors.^7^ Although many of the modifiable risk factors included in the report are related to midlife health behaviors and illnesses, air pollution was only included as a modifiable environmental factor in late life. It remains unclear whether air pollution exposure in midlife may also be relevant for dementia risk due to the logistical challenges of studying long term exposure to air pollution prior to the development of underlying neuropathological disease changes,^7^ given the fact that underlying disease pathology accumulates decades prior to a diagnosis.^3^ Assessing memory performance in a cognitively normal cohort in relation to annual air pollution estimates a decade before cognitive testing can allow for an approximation of an etiologically relevant exposure window prior to AD diagnosis. Leveraging this type of study design may help us better understand whether air pollution exposure earlier in life is associated with cognitive health, beyond the late-life exposures emphasized in the Lancet Commission report.

The study of air pollution’s impact on dementia risk is further complicated by the diversity of chemical components that comprise canonical air pollutants, such as fine particulate matter. Fine particulate matter with a diameter of 2.5 micrometers or smaller (PM_2.5_) is of particular concern due to its small size and ability to cross the blood-brain barrier. However, PM_2.5_ is not one chemical compound, but rather a complex mixture of multiple different components and trace elements. Despite the established link between PM_2.5_ and AD^7^ it is still unknown which specific compounds are the drivers of this association. The neurotoxicity of some PM_2.5_ components has been established in animal studies but is still unknown in the context of humans.^8,9^ To inform air pollution reduction as a potential strategy for population-level AD prevention, it is critical to understand which PM_2.5_ components are most harmful for human brain health, so that source-specific regulations can be implemented. However, because individual PM_2.5_ components may be highly correlated, it can be difficult to isolate the effect of a particular component or groups of components using traditional regression approaches.

Thus, in this study, we aimed to evaluate whether exposure to PM_2.5_ in midlife is associated with global cognition and visual memory performance, and which specific PM_2.5_ components and trace elements are most strongly associated with differences in cognition. We examined this association in an (at baseline) cognitively normal cohort of adults 45 years and older in Atlanta with repeated cognitive assessments over time and PM_2.5_ exposure estimates 10 years prior to cognitive testing. We used two environmental mixture methods, weighted quantile sum (WQS)^10^ regression and quantile g-computation^11^ to estimate both the total effect of PM_2.5_ on cognition and identify the main component drivers of the total effect. We additionally examined potential non-linear associations for individual components and the PM_2.5_ mixture to further characterize the relationship between PM_2.5_ and cognition.

## Methods

### Study Population

Data were drawn from the Emory Healthy Brain Study (EHBS), a longitudinal cohort study of cognitive aging. Participants were recruited from the Atlanta metro area starting in 2016 and the study is presently ongoing. Participants are tested every two years via an in-person neurocognitive test battery. Further details on EHBS, including eligibility criteria, have been previously published.^12^ For the present analyses, we restricted to participants with complete baseline covariate data (age, race, ethnicity, education level, neighborhood socioeconomic status), as well as complete air pollution data and data for at least one of the outcomes. All participants provided written informed consent, and the study was approved by the Emory University IRB.

### Exposure Assessment

We examined 15 PM_2.5_ components, comprising five major mass contributors—elemental carbon (EC), organic carbon (OC), nitrate (NO_3_^-^), ammonium (NH_4_^+^), and sulfate (SO_4_^2-^) and 10 trace elements, including bromine (Br), calcium (Ca), copper (Cu), iron (Fe), lead (Pb), nickel (Ni), potassium (K), silicon (Si), vanadium (V), and zinc (Zn), using annual mean concentration estimates from NASA’s Socioeconomic Data and Application Center (SEDAC). Annual mean concentrations for each component were estimated across the contiguous United States from 2000 to 2019 at a spatial resolution of 50 m × 50 m in urban areas and 1 km × 1 km in non-urban areas using super learning and ensemble weighted-averaging models. Model details have been described previously.^13^ In brief, the models were trained on data from 987 monitoring sites and incorporated 166 predictor variables, including temporal and geographic indicators, satellite-derived measures, meteorological data, and emission source surrogates. Cross-validated performance was high across the contiguous United States, with R² values ranging from 0.86 (OC) to 0.96 (SO_4_^2-^) for major components and from 0.79 (Cu) to 0.88 (Zn) for trace elements.^13^

Annual exposures were assigned to each participant-year based on the geocoded residence for that year. To reduce exposure misclassification from residential mobility, we reconstructed each participant’s residential history and assigned annual air pollution exposures to each address.

For each address, we identified the nearest grid cell by nearest-neighbor search and assigned annual mean exposure concentrations. These exposures were assigned to each participant based on their historical residential addresses during the 5-year time window 10 years prior to each neurocognitive testing visit, reflecting a biologically plausible window of effect.^3^ For example, if a cognitive test visit occurred in 2020, the exposures were assigned based on the residential addresses of the participant during 2005-2009, and then the 5-year average exposure was calculated based on these years.

Historical addresses were obtained from a commercial residential records database (LexisNexis®). Of 2,049 participants, 1,487 had LexisNexis records. For participants with LexisNexis records, we cleaned the data by excluding non-residential and non-geocodable entries (e.g., PO/rural-route boxes and addresses lacking a numeric street number), standardizing occupancy dates to monthly resolution, and dropping records shorter than three months or ending before 1990. We then resolved overlapping occupancy periods iteratively, truncating any address span that extended into the start of the next, until each participant’s timeline was internally consistent. Addresses were geocoded with the ArcGIS service via the *tidygeocoder* R package; low-confidence matches were manually reviewed and corrected, addresses that could not be confidently geocoded were excluded, and the analysis was restricted to the contiguous United States. From these geocoded spans we built an annual residential timeline (2000–2019), assigning each year to the address occupied using a mid-year cutoff. Participants without any LexisNexis records were assigned their baseline residential (or mailing) address for all years. For participants with LexisNexis records, gaps in the annual timeline were filled by carrying the nearest available record forward or backward in time, with any remaining gaps filled using the participant’s baseline address.

To improve comparability across effect estimates for different PM_2.5_ components and trace elements with substantially different concentration ranges, all exposures were expressed per interquartile range (IQR) increase in single-pollutant models and per quintile increase in mixture models.

### Cognitive Outcomes

Cognitive function was assessed at each in-person study visit approximately every two years using a battery of standardized tests spanning multiple domains. For the purpose of this study, our primary focus was on visual episodic memory due to the prior findings in this cohort demonstrating the sensitivity of visual memory performance to early AD-related neuropathological changes.^6^ We also included tests of global cognition to capture any potential associations with cognition more broadly. Global cognition was assessed using the Montreal Cognitive Assessment (MoCA)^14^, a 30-point screening instrument sensitive to mild cognitive impairment. Visual memory was assessed using the Rey Complex Figure Test (RCFT)^15,16^ Immediate Recall score, in which participants reproduce a complex geometric figure from memory several minutes after copying it. Both cognitive test scores were z-scored for comparability across cognitive tests. The analytic sample for each cognitive outcome varied due to differential item-level missingness across cognitive tests.

### Covariates

Based on prior literature and directed acyclic graph (DAG) analysis (Figure S1), we adjusted all models for the following covariates measured at baseline (with the exception of age, which is time varying): age, sex, race (Black/White; information on other racial groups was not collected given sample composition), ethnicity (Hispanics/non-Hispanic), educational attainment (categorized as high school or less, college graduate, or graduate degree), and neighborhood socioeconomic status. Neighborhood socioeconomic status was operationalized using the 2020 Area Deprivation Index (ADI) National Rank, a composite measure of material deprivation derived from 17 census indicators, with higher values indicating greater deprivation.^17^ Although prior work comparing approaches to account for practice effects has found that adjustment does not change estimates of association,^18^ we additionally adjusted for an indicator for the first cognitive assessment in all models because air pollutant concentrations declined over time (Table S1, Figure S2) and the number of first tests also declined after study enrollment began in 2016 (Figure S3). Without this adjustment, the known lower performance on first versus second tests, combined with time trends in the exposure and outcome, could produce a spurious association between air pollution and cognition.

### Statistical Analysis

#### Mixture Analyses: Weighted Quantile Sum (WQS) Regression

To evaluate the joint association between the PM_2.5_ mixture (the 5 major PM_2.5_ components and 10 trace elements) and each cognitive outcome, we applied WQS regression. In this approach, each component in the exposure mixture was categorized into its quintiles and then all categorized components were simultaneously placed into the model as joint exposures, and a constrained weighted index was constructed, with weights estimated via bootstrap resampling (b = 100 bootstraps) and constrained to sum to one. We implemented WQS in the negative direction (i.e., constrained to detect adverse effects) given strong prior evidence that air pollution exposure is harmful to cognitive health.^7^ The resulting WQS index represents the combined effect of the mixture, and the component weights reflect the relative contribution of each mixture component.^10^ The inverse of the number of components included in the model was used as the threshold to determine significant weights (in this case 0.067 or about 7%).^19^ Analyses were conducted separately for each cognitive domain.

To accommodate the repeated outcome measures design, we applied an extension of WQS to a mixed-effects framework. Inference was conducted in repeated holdout validation sets (r= 100 repeated holdouts) to improve estimate stability, and a mixed-effects model was fit in the holdout datasets to account for within-person correlation across visits, yielding statistically valid inference relating the weighted index to each cognitive outcome.^20^ To further ensure appropriate treatment of our repeated measures data, we conducted the data splitting in WQS for training vs validation sets based on subject ID rather than resorting to the default WQS random data splitting by row in order to avoid including the same individuals in both the training and validation sets. These analyses were carried out using the *gWQS* and *nlme* packages in R.

#### Non-linear associations

To characterize the functional form of the individual component exposure–response relationship for PM_2.5_ components identified as top mixture drivers with WQS for cognitive function among all 15 examined components, we fit natural cubic spline terms within individual pollutant linear mixed models using the *splines* R package. The degrees of freedom were selected via AIC-based comparison (df = 2 – 6), with an average optimal value of 4.44; df = 4 was used in all final models. Predicted values and 95% confidence intervals were plotted across the observed exposure range to visualize potential non-linearities, including threshold effects. Additionally, local slopes were estimated using finite differences of the spline functions. Turning points for local slopes were identified based on curvature in the spline-fitted curves, defined by changes in local slopes, with candidate points selected based on the magnitude of slope variation and a minimum separation constraint across the exposure range.

### Sensitivity Analyses

#### Single-Pollutant Models

To complement mixture analyses, we fitted single-pollutant linear mixed-effects models regressing each cognitive outcome on each PM_2.5_ component, with adjustment for the same covariates as in the mixture analyses. We included a random intercept for participant ID to account for the correlated structure of repeated observations over time within individuals. These models are presented as supplementary analyses and were interpreted with the caveat that single-pollutant estimates may be confounded by correlated co-exposures, limiting their ability to validly isolate component-specific effects.

#### Mixture Analyses: Quantile G-Computation

As a sensitivity analysis, we additionally examined PM_2.5_ as a mixture using quantile g-computation. Unlike WQS, quantile g-computation does not constrain all weights to be in the same direction, permitting individual components to be positively or negatively associated with outcomes simultaneously. Quantile g-computation estimates the total effect of a simultaneous one-quantile increase in all mixture components, using g-computation to derive the overall mixture effect on the outcome. As with WQS, this approach additionally yields exposure-specific weights representing each component’s proportional contribution to the total mixture effect. All analyses were done using the *qgcomp* package in R. The model was fitted with five quantiles of exposure and 200 bootstrap samples. The “ID” argument was used to sample participant IDs, rather than rows, with replacement in bootstrap iterations to calculate appropriate standard errors for repeated observations among individuals over time. Results from this approach were compared to WQS findings to assess robustness.

To assess potential non-linear relationships between the exposure mixture and cognitive outcomes, a sensitivity analysis was conducted using quantile g-computation (q=5) with a fourth-degree polynomial for the mixture score.

#### Restricting to First Cognitive Test

To evaluate the robustness of our estimated linear associations, we conducted sensitivity analyses restricting the outcome to only the first cognitive test, as opposed to examining all repeated measures. Although our primary models adjusted for a visit-one indicator to account for temporal trends in the exposure and outcome, residual confounding from underlying time structure may persist. This sensitivity analysis was particularly important for the mixture models. Because mixture approaches simultaneously incorporate multiple co-exposures, covariate adjustment can be more complex and may not fully eliminate confounding related to temporal patterns. Running the test-1-restricted models therefore allowed us to evaluate the robustness of our findings to potential temporal confounding that could be more difficult to control in multi-exposure frameworks and allowed us to triangulate findings to better identify key components driving the total mixture association.

All analyses were conducted using R version 4.5.3, except for the WQS models, which were performed on a high-performance computing cluster using R version 4.5.2. Statistical significance was evaluated at a α = 0.05 threshold. All effect estimates are presented with 95% confidence intervals.

#### Restricting to participants with available residential history information from LexisNexis

To ensure that our results were not affected by exposure misclassification, given our strategy of substituting the participants’ baseline address in for all exposure years when their residential history was not available, we conducted a sensitivity WQS analysis among only those 1,487 participants who had LexisNexis records.

#### Removing outliers

To additionally ensure that results were not driven by any outlying test scores, we used box and whisker plots to examine outliers, using Tukey’s rule to classify outliers as at either Q1 − 1.5×IQR or Q3 + 1.5×IQR, and reran the WQS model with outliers removed.

## Results

### Population characteristics

The total sample sizes for the cognitive outcomes was 2,400 participants with 5,477 total observations for global cognition and 2,668 participants with 5,292 total observations for visual memory. After restricting to non-missing covariate data, our maximum analytic sample was 2,049 participants and 4,337 total observations from up to five clinic visits per participant; the analytic sample for each analysis varied based on the degree of missingness for each cognitive test (global cognition: 4,311 records from 2,041 participants; visual memory: 4,261 records from 2,033 participants). The median age at the baseline visit was 63 years, corresponding to an exposure window between the ages of 48-52 based on exposure average construction. This median age was consistent for both participants with only one visit and those with multiple repeated measured (Table 1; Table S2). The majority of participants were female and non-Hispanic White. Sex, race, and ethnicity ratios were similar across study visits, with a slightly increasing proportion of female participants across visits. About half of baseline participants were college graduates (52.5%), about 45% had a graduate degree, and only about 3% had a high school level education or less. The median ADI National Rank for participants was 28 (around the top third nationally) at the baseline visit (Table 1).

**Table 1.** Demographic characteristics and cognitive test scores for Emory Health Brain Study participants across up to five study visits (2016 - 2025) (N = 4,337 person-visits).

|  | **Visit 1<br>(N=2049)** | **Visit 2<br>(N=1238)** | **Visit 3<br>(N=682)** | **Visit 4<br>(N=340)** | **Visit 5<br>(N=28)** |
|---|---|---|---|---|---|
| **Sex** |  |  |  |  |  |
| Male | 683 (33.3%) | 418 (33.8%) | 206 (30.2%) | 96 (28.2%) | 5 (17.9%) |
| Female | 1366 (66.7%) | 820 (66.2%) | 476 (69.8%) | 244 (71.8%) | 23 (82.1%) |
| **Age** |  |  |  |  |  |
| Mean (SD) | 63.0 (6.79) | 66.0 (6.70) | 67.7 (6.78) | 69.1 (6.63) | 71.3 (6.00) |
| Median [Min, Max] | 63.2 [45.2, 77.0] | 66.1 [47.4, 81.4] | 67.9 [49.2, 83.6] | 69.7 [51.7, 82.4] | 72.8 [56.8, 82.1] |
| **Race** |  |  |  |  |  |
| White | 1617 (78.9%) | 1068 (86.3%) | 612 (89.7%) | 311 (91.5%) | 22 (78.6%) |
| Black | 432 (21.1%) | 170 (13.7%) | 70 (10.3%) | 29 (8.5%) | 6 (21.4%) |
| **Ethnicity** |  |  |  |  |  |
| Not Hispanic | 1995 (97.4%) | 1204 (97.3%) | 669 (98.1%) | 332 (97.6%) | 27 (96.4%) |
| Hispanic | 54 (2.6%) | 34 (2.7%) | 13 (1.9%) | 8 (2.4%) | 1 (3.6%) |
| **Educational Level** |  |  |  |  |  |
| High School degree | 53 (2.6%) | 26 (2.1%) | 16 (2.3%) | 8 (2.4%) | 2 (7.1%) |
| College degree | 1075 (52.5%) | 639 (51.6%) | 342 (50.1%) | 162 (47.6%) | 16 (57.1%) |
| Graduate degree | 921 (44.9%) | 573 (46.3%) | 324 (47.5%) | 170 (50.0%) | 10 (35.7%) |
| **ADI National Rank** |  |  |  |  |  |
| Mean (SD) | 32.1 (21.2) | 30.7 (20.7) | 30.4 (20.5) | 29.8 (20.7) | 34.6 (19.6) |
| Median [Min, Max] | 28.0 [1.00, 97.0] | 27.0 [1.00, 96.0] | 26.0 [1.00, 96.0] | 24.0 [2.00, 95.0] | 32.5 [3.00, 74.0] |
| **Year** |  |  |  |  |  |
| Mean (SD) | 2020 (2.5) | 2022 (2.0) | 2023 (1.4) | 2024 (0.8) | 2025 (0.5) |
| Median [Min, Max] | 2020 [2016, 2025] | 2021 [2018, 2025] | 2022 [2020, 2025] | 2024 [2022, 2025] | 2025 [2024, 2025] |
| **Original Cognitive Test Scores** |  |  |  |  |  |
| **Global Cognition (Montreal Cognitive Assessment)** |  |  |  |  |  |
| Median [Q1, Q3] | 27.0 [25.0, 28.0] | 27.0 [26.0, 29.0] | 28.0 [26.0, 29.0] | 28.0 [26.0, 29.0] | 26.0 [26.0, 27.5] |
| [Min, Max] | [16.0, 30.0] | [16.0, 30.0] | [11.0, 30.0] | [18.0, 30.0] | [22.0, 30.0] |
| Missing | 16 (0.8%) | 4 (0.3%) | 4 (0.6%) | 1 (0.3%) | 1 (3.6%) |
| **Visual Memory (Rey Complex Figure Test Immediate Recall)** |  |  |  |  |  |
| Median [Q1, Q3] | 18.0 [13.5, 23.0] | 20.5 [15.0, 24.5] | 21.0 [16.0, 26.0] | 21.5 [16.5, 26.0] | 19.0 [16.5, 25.0] |
| [Min, Max] | [0, 35.0] | [0.500, 35.0] | [3.00, 36.0] | [3.00, 35.0] | [10.0, 32.0] |
| Missing | 33 (1.6%) | 20 (1.6%) | 15 (2.2%) | 5 (1.5%) | 3 (10.7%) |
| **Z-scale Cognitive Test Scores** |  |  |  |  |  |
| **Global Cognition (Montreal Cognitive Assessment)** |  |  |  |  |  |
| Median [Q1, Q3] | 0.0911 [-0.746, 0.510] | 0.0911 [-0.327, 0.928] | 0.510 [-0.327, 0.928] | 0.510 [-0.327, 0.928] | -0.327 [-0.327, 0.300] |
| [Min, Max] | [-4.51, 1.35] | [-4.51, 1.35] | [-6.60, 1.35] | [-3.67, 1.35] | [-2.00, 1.35] |
| Missing | 16 (0.8%) | 4 (0.3%) | 4 (0.6%) | 1 (0.3%) | 1 (3.6%) |
| **Visual Memory (Rey Complex Figure Test Immediate Recall)** |  |  |  |  |  |
| Median [Q1, Q3] | -0.146 [-0.809, 0.590] | 0.222 [-0.588, 0.811] | 0.296 [-0.441, 1.03] | 0.369 [-0.367, 1.03] | 0.00110 [-0.367, 0.884] |
| [Min, Max] | [-2.80, 2.36] | [-2.72, 2.36] | [-2.35, 2.50] | [-2.35, 2.36] | [-1.32, 1.91] |
| Missing | 33 (1.6%) | 20 (1.6%) | 15 (2.2%) | 5 (1.5%) | 3 (10.7%) |

\* N represents person-visits with available data for at least one cognitive test.
\*\* ADI = Area Deprivation Index; PM<sub>2.5</sub> = fine particulate matter with diameters that are generally 2.5 micrometers and smaller

Median MoCA score ranged from 26-28 across visits, with overall MoCA scores across visits ranging from 16 to 30. The median RCFT Immediate Recall scores also varied little across visits (18-21.5). However, the overall range of scores was much wider, ranging from 0-35 (Table 1).

These trends were consistent when restricting to just the subgroup of individuals with at least four visits (Table S1.)

### Exposure Characteristics

Between 2000 and 2019, annual average exposures to most of the 5 measured PM_2.5_ major components among EHBS participants declined substantially (Figure S2). The steepest and most consistent decreases were in secondary inorganic species: sulfate fell by roughly 75%, and ammonium and nitrate followed similar downward trajectories. Elemental and organic carbon also declined, although in a less consistent pattern. The 10 trace elements showed more heterogeneous patterns. Vanadium peaked in the mid-2000s and then dropped sharply by 2009. Bromine stayed relatively stable until a steep decline after 2016. Calcium, iron, silicon, potassium, and zinc fluctuated from year to year with modest overall declines. In contrast, copper, lead, and nickel followed U-shaped trends, reaching their lowest levels around 2013– 2015 before rising again after 2016; however, this U-shaped trend appears to be an artifact of the U.S. Environmental Protection Agency Chemical Speciation Network (CSN), which provides the component measurements for the SEDAC models, as the CSN underwent network-wide changes in instrumentation, laboratory techniques, and data processing that occurred starting in 2015, with several trace elements exhibiting abrupt concentration changes at the time of this transition.^21^ Mean and median concentrations of all components among participants declined across study visits (Table S1), consistent with the general decline in all component levels between 2005 and 2015, the exposure years included in analyses.

In 2010, the mid-year of the exposure data time span, the spatial distribution of exposure varied by component as expected (Figure S4). Primary components linked to traffic and urban activity showed the clearest urban-to-suburban gradients. Elemental carbon was highest in the urban core and along major highway corridors. Metals associated with brake, tire, and road dust (copper, iron, and zinc) were also concentrated in central Atlanta, and these metals varied the most across participants in 2010 (e.g., Fe: 39.1–147.7 ng/m³; Cu: 0.81–7.90 ng/m³; Zn: 2.34– 14.94 ng/m³). Organic carbon and bromine also peaked centrally, as did calcium, whose highest values were in the south-central core, possibly reflecting construction and road dust. NO₃⁻ and NH₄⁺ were likewise higher in the urban core. This may reflect ammonium nitrate forming near urban NOx sources, along with urban NH₃ from vehicles. However, both varied over a narrow range (NO₃⁻: 0.42–1.00 ug/m^3^; NH₄⁺: 0.66–1.49 ug/m^3^), so the absolute differences between urban and suburban participants were relatively small. SO₄²⁻, which forms mainly regionally from SO₂, was more evenly distributed, with a narrow range (2.34–3.43 ug/m^3^) and elevated values scattered at the edges of the metro area. Ni and V showed little systematic gradient. In contrast, crustal and biomass-burning markers were higher in outlying areas: Silicon was elevated in the southern and western periphery, and K showed scattered high values in suburban and exurban locations, consistent with soil dust and residential or agricultural burning. Together, these patterns show that primary, locally emitted components contribute most to the spatial variation in exposure, while secondary species vary more over time than across space.

PM_2.5_ components were all positively correlated with each other across the study period, with the exception of silicon, which had essentially no correlation with nitrate, elemental carbon, bromine, copper, nickel, and zinc (Figure 1a). The strongest correlation was between sulfate and ammonium (r = 0.93). As this correlation plot includes all repeated measures and a multiyear average, these correlations reflect both spatial and temporal relationships between pollutants. When examining correlations between exposures just in the year 2010 (the exposure time frame midyear) to isolate spatial correlations (Figure 1b), the correlation between sulfate and ammonium dropped to 0.64 and silicon was weakly negatively correlated with all pollutants, except sulfate, calcium, and nickel, with which it had weak correlations.

**Figure 1.**
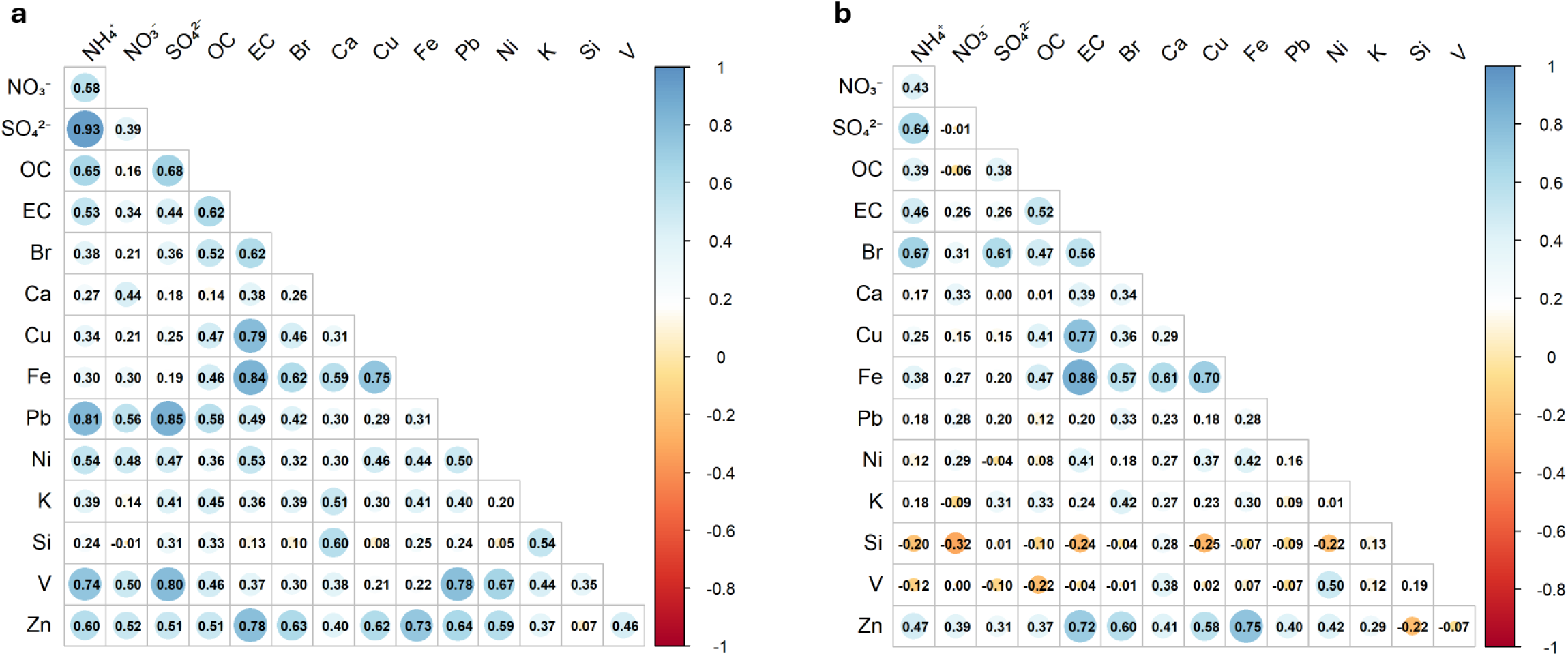
Correlation of PM_2.5_ components. Pearson Correlation plots of 15 PM_2.5_ major components and trace elements of (a) 5-year average exposure window assessed 10 years prior to cognitive testing (4,337 records from 2016 to 2025 from 2, 049 EHBS participants), (b) annual average concentration in 2010 among 2,049 EHBS participants. The year 2010 was selected because it represents the midpoint of the exposure years included in the analysis. Concentrations of the five PM_2.5_ major components (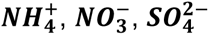, OC, and EC) are expressed in micrograms per cubic meter (µg/m³), whereas trace element concentrations are expressed in nanograms per cubic meter (ng/m³). PM_2.5_ = fine particulate matter with a diameter of 2.5 micrometers and smaller; EHBS = Emory Healthy Brain Study

### PM_2.5_ Major Components and Trace Elements and Cognitive Test Scores

First, we estimated associations between 15 PM_2.5_ components and cognitive function in the EHBS. We used a WQS model that accounts for the correlated nature of the 15 components to identify which components are strongly associated with the outcomes. After adjusting for sex, age, race, ethnicity, education level, national ADI rank, and whether the visit was the participant’s first, WQS models showed that increased levels of PM_2.5_ components and trace elements were associated with statistically significantly poorer performance in global cognition and visual memory, with the strongest associations observed for the visual memory domain (per one quintile increase in total mixture:-0.06 SD, 95% CI: -0.09, -0.04; Figure 2a). Top PM_2.5_ components driving the associations differed between global cognition and visual memory. For global cognition, the top drivers (defined as the components with weights surpassing the 7% WQS threshold based on the inverse of the number of components in the model) were sulfate, potassium, silicon, and vanadium (Figure 2b); for visual memory, the top drivers were sulfate, calcium, copper, lead, silicon, and vanadium (Figure 2c). Mixture results using quantile g-computation indicated a null total effect for global cognition, while the effect size for visual memory was consistent with the WQS findings. Component weights for the negative component of the effect for visual memory were also largely consistent with the WQS weights when using the WQS 7% significance threshold, with the exception of silicon, which did not appear to be a major effect driver in the quantile g-computation models (Figure 3).

**Figure 2.**
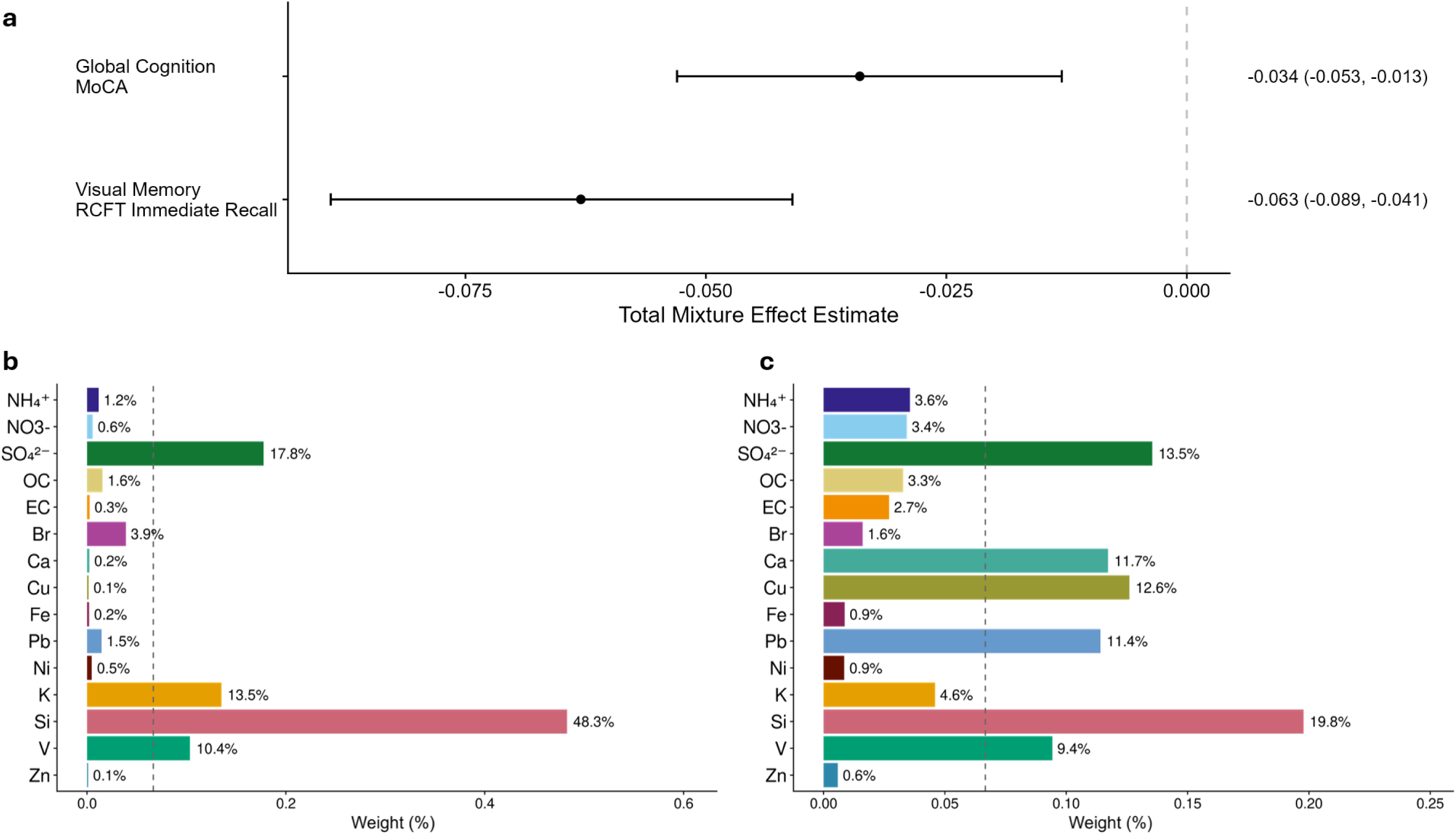
Mixture effect of PM_2.5_ components and trace elements on cognitive scores using a weighted quantile sum (WQS) regression model. (a) Forest plot of total mixture effect estimates for PM_2.5_ components and trace elements on cognitive outcomes; WQS weight bar plots representing the proportion contributed to the total effect by each component for (b) global cognition (MoCA; 4,311 records from 2,041 EHBS participants and (c) visual memory (RCFT IR; 4,261 records from 2,033 EHBS participants). All associations were estimated using WQS regression, adjusting for sex, race, age, ethnicity, educational level, national ADI rank, and whether the visit was the participant’s first, with a random intercept for individua. All WQS models were fitted using repeated holdout validation (rh = 100) with 100 bootstrap samples (b = 100). The dashed line indicates the WQS statistical significance threshold (0.067), defined as the reciprocal of the number of mixture components. Mixture variables were categorized into quintiles (q = 5) for WQS, so the total effect is interpreted as standard deviation increase in the outcome per quintile increase in all exposures simultaneously. All air pollution variables represent 5-year average exposure window assessed 10 years prior to cognitive testing. PM_2.5_ = fine particulate matter with a diameter of 2.5 micrometers and smaller; EHBS = Emory Healthy Brain Study; WQS = Weighted Quantile Sum; MoCA = Montreal Cognitive Assessment; RCFT IR= Rey Complex Figure Test Immediate Recall

**Figure 3.**
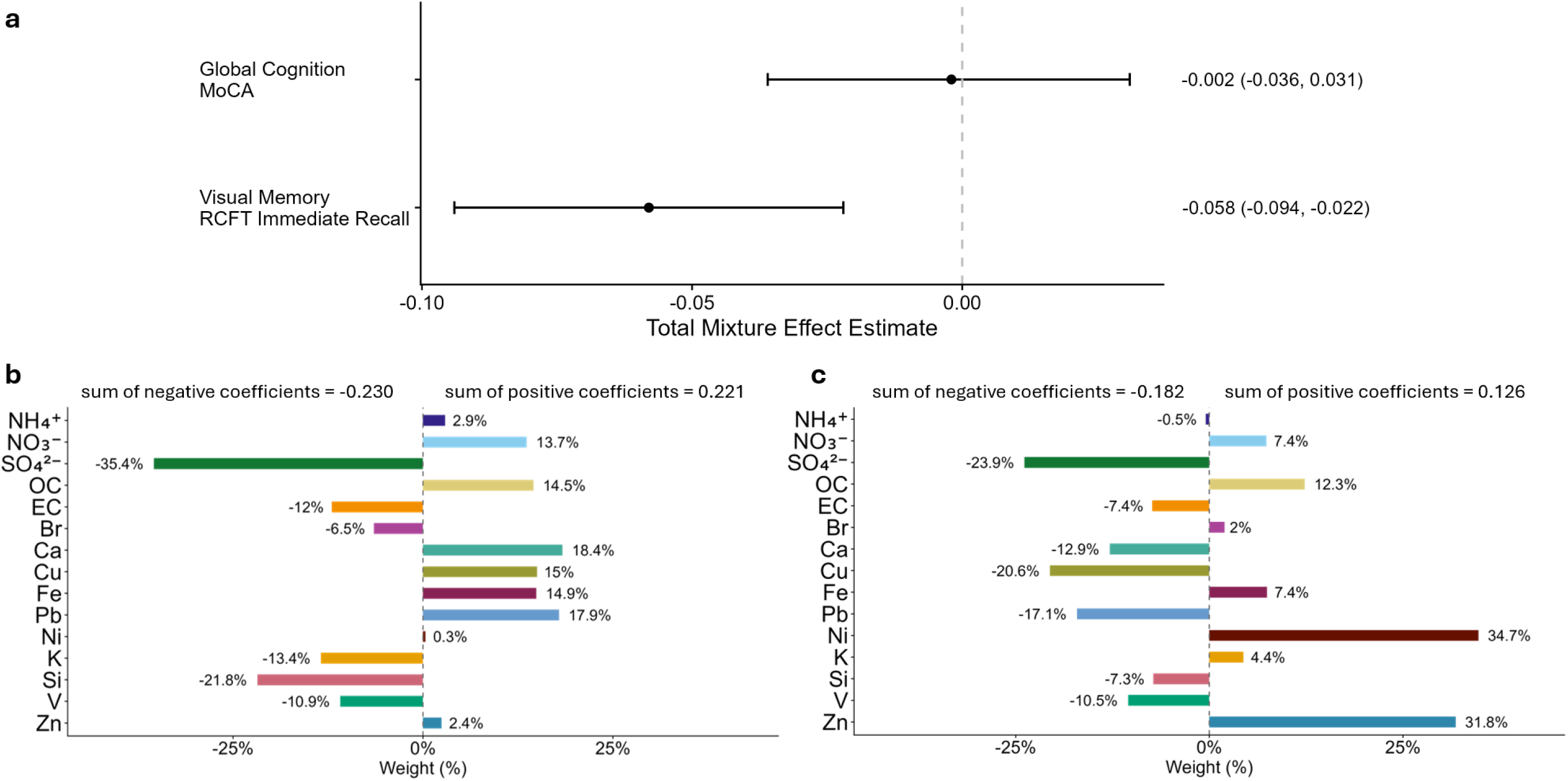
Mixture effect of PM2.5 components and trace elements on cognitive scores using a quantile g-computation (QGcomp) model. (a) Forest plot of total mixture effect estimates for PM_2.5_ components and trace elements on cognitive outcomes; Qgcomp weight bar plots representing the proportion contributed to the total effect by each component for (b) global cognition (MoCA; 4,311 records from 2,041 EHBS participants) and (c) visual memory (RCFT IR; 4,261 records from 2,033 EHBS participants), respectively. All associations were estimated using Qgcomp, adjusting for sex, race, age, ethnicity, educational level, national ADI rank, and whether the visit was the participant’s first, with a random intercept for individuals. All Qgcomp models were fitted with 200 bootstrap samples (b = 200). The mixture variables were categorized into quintiles (q = 5), so total effect is interpreted as standard deviation increase in the outcome per quintile increase in all exposures simultaneously. Positive weights indicate components contributing to higher cognitive scores, whereas negative weights indicate components contributing to lower cognitive scores, consistent with better and worse cognitive performance, respectively. All weights should be interpreted in the context of the sum of negative or positive coefficients depending on the weight’s direction. For example, in panel C, the weight for SO_4_^2-^ should be interpreted as 23.9% of -0.182 and the weight for OC should be interpreted as 12.3% of 0.126. PM_2.5_ = fine particulate matter with a diameter of 2.5 micrometers and smaller; Qgcomp = Quantile G-Computation; EHBS = Emory Healthy Brain Study; MoCA = Montreal Cognitive Assessment; RCFT IR= Rey Complex Figure Test Immediate Recall

Single-pollutant models adjusted for the same covariates similarly yielded predominantly negative associations between PM_2.5_ components and global cognition and visual memory, with some, but not all top drivers in the WQS models showing the strongest relationships with these outcomes (Figure S5). For global cognition, sulfate, lead, silicon and vanadium were statistically significant and negatively associated with the outcome, while copper was statistically significantly positively associated with the outcome; for visual memory, all components besides copper and iron were statistically significantly associated with the outcome. However, ammonium, sulfate, lead, and vanadium stood out as having the strongest relationships with visual memory, all four indicating a greater than 0.1 standard deviation decrease in visual memory score per IQR increase in the exposure (Figure S5). When examining single-pollutant associations for visit one only, only copper was associated with global cognition scores, in the positive direction; ammonium, sulfate, calcium, lead, potassium, silicon, and vanadium were all negatively associated with visual memory score (Figure S6).

Sensitivity analyses examining the mixture at only one time point, using participants’ first test score and excluding all other test scores, showed generally consistent results, although total mixture effect estimates were slightly attenuated (Figure S6). Notably, for the visual memory visit one models, sulfate emerged as the top driver in WQS and quantile g-computation models and ammonium’s contribution jumped from 4% in the repeated measures WQS models to 12% in the visit one WQS models, and from only about 1% in the repeated measures quantile g-computation models to 14% in the visit one quantile g-computation models (Figure S6).

### Non-linear Associations

Among the main drivers identified by WQS, silicon, calcium, and lead were largely linearly associated with visual memory, while sulfate, copper, and vanadium all showed evidence of non-linear associations when modeled with restricted cubic splines with 4 degrees of freedom (Figure 4). The negative relationship between sulfate and visual memory and vanadium and visual memory appeared to be largely driven by the negative effects at higher concentration levels (Figure 4). A similar non-linear relationship was observed between sulfate and global cognition (Figure S7). However, the overall mixture appeared to be linearly associated with both outcomes, even when modeled with a fourth-degree polynomial term (Figure S8).

**Figure 4.**
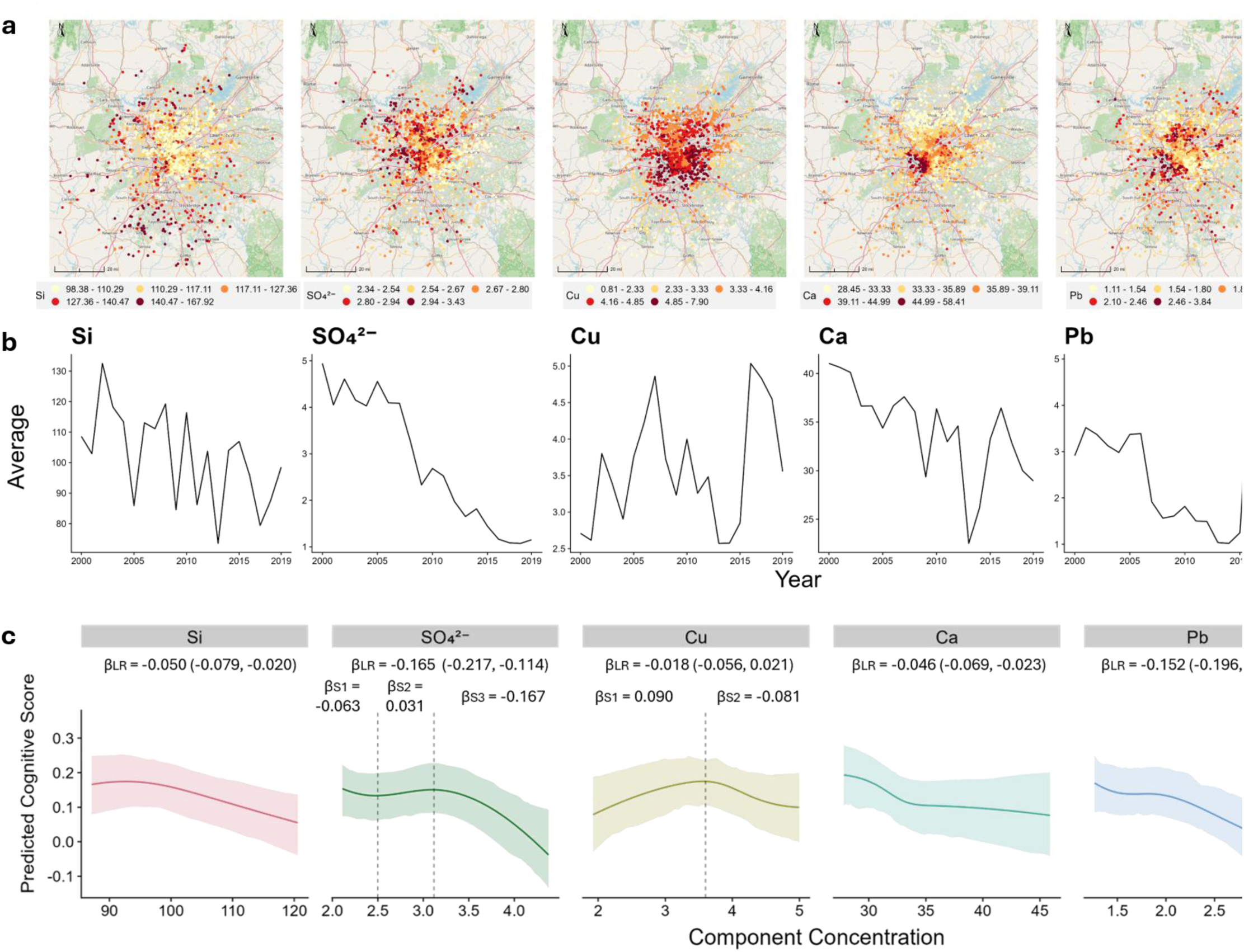
Secondary analysis for PM_2.5_ components and trace elements associated with visual memory, as identified by WQS regression. (a) Spatial distributions of 6 PM_2.5_ major components and trace elements selected by WQS using the WQS “significance” threshold of 0.067, defined as the reciprocal of the number of mixture components, among 1,904 EHBS participants residing in the Metro Atlanta area in 2010. Residential locations were projected to Web Mercator (EPSG:3857) for visualization. Concentrations were classified into five groups using the Jenks natural breaks optimization method. (b) Temporal trends in annual average exposure levels of the 6 identified components among 2,049 EHBS participants from 2000 to 2019. Exposure estimates were available for all participants across all study years, providing complete longitudinal coverage. (c) Dose–response curves for 6 significant visual memory–exposure associations among 2,033 EHBS participants with RCFT IR assessments were estimated using restricted cubic spline models (df = 4), corresponding to the median optimal degrees of freedom selected by Akaike information criterion. Estimates and 95% confidence intervals from single-pollutant linear mixed models are shown in each panel (β_LR_). Dashed lines indicate turning points, and segment-specific mean slopes are annotated (β_Si_ where *i* is the segment number). Turning points were identified as locations with the largest absolute changes in local slopes, subject to a minimum separation of 10% of the exposure range to ensure distinct inflection regions. Concentrations of the PM2.5 major component (***SO***_4_^2−^) are expressed in micrograms per cubic meter (µg/m³), whereas trace element concentrations are expressed in nanograms per cubic meter (ng/m³). All air pollution variables represent 5-year average exposure window assessed 10 years prior to cognitive testing. PM_2.5_ = fine particulate matter with a diameter of 2.5 micrometers and smaller; WQS = Weighted Quantile Sum regression; RCFT IR= Rey Complex Figure Test Immediate Recall; EHBS = Emory Healthy Brain Study

#### Restricting to participants with available residential history information from LexisNexis

After restricting to the 1,487 participants with historical address records from LexisNexis (3,528 records from 1,490 EHBS for global memory and 3,484 records from 1,485 EHBS participants for visual memory), the point estimate for global cognition became marginally stronger, although the 95% confidence interval was wider and crossed the null. Results for visual memory, on the other hand, were almost unchanged, with only a slight widening of the 95% confidence interval (Figure S9). There were no notable differences in demographics of this subgroup (Table S3).

#### Removing outliers

We identified 9 outliers for global cognition and 1 outlier for visual memory. After removing these outliers from our analytic sample, point estimates and confidence intervals were nearly unchanged (Figure S10).

## Discussion

In this study, we examined the association between exposure to specific PM_2.5_ components and cognitive performance 10 years after exposure. We specifically focused on memory performance, as memory impairments, particularly in visual episodic memory, are some of the earliest external signals of AD progression. Overall, in our sample of 2,033 cognitively normal individuals from the EHBS (with repeated measures totaling 4,261 observations), we found that exposure to higher total PM_2.5_ concentrations over 5 years in midlife (approximately ages 48-52 for most participants) was associated with worse visual memory function 10 years later. The PM_2.5_ components that were consistently identified as top drivers of this association across both mixture approaches were sulfate, calcium, copper, lead, and vanadium. Sulfate in particular appeared to be a key contributor to the mixture effect. This was the only component that was robustly associated with visual memory performance across all models, including sensitivity analyses, and was consistently either the most highly associated or the second most highly associated with visual memory. In non-linear models, negative associations with sulfate were strongest at sulfate levels above ∼3 micrograms per cubic meter.

Sulfate is a secondary pollutant that forms when sulfur dioxide emitted from fossil fuel combustion at power plants and industrial facilities is oxidized to sulfuric acid (H_2_SO_4_). In the US, the power sector is responsible for about 44% of all sulfur dioxide emissions.^22^ From a statistical perspective, sulfate represents a particularly challenging constituent to isolate within the multipollutant mixture due to its pronounced collinearity with ammonium (r = 0.93), a relationship that reflects both their coupled behavior as atmospheric reactants as well as their correlated decline over time. Given this tight collinearity between sulfate and ammonium, WQS may underestimate ammonium’s contribution to the mixture effect, as its weight is suppressed in favor of sulfate across bootstrap iterations — an artifact of their shared variance rather than a reflection of true relative importance. We also examined the relationship between the PM_2.5_ mixture and visual memory using only scores from the first visit. Because about half of first test visits occurred between 2016 and 2019, this restriction removed part of the temporal component of the exposure, weakening the correlation between ammonium and sulfate. In this analysis, ammonium was a top driver of the total mixture effect. This finding further suggests that the repeated-outcomes models underestimated ammonium’s contribution. However, since ammonium is largely present in the particle phase as ammonium sulfate, formed when ammonia neutralizes sulfuric acid produced from sulfur dioxide emissions, regulating sulfur dioxide emissions also reduces particulate ammonium. In the southeastern United States, sulfate concentrations fell by about 70% over 15 years as sulfur dioxide emissions from coal-fired power plants declined, while ammonia emissions stayed largely steady.^23^ Over the same period, particulate ammonium decreased along with sulfate, with little offsetting increase in ammonium nitrate.^24^^25^ This suggests that sulfur dioxide controls have been an effective way to reduce particulate ammonium in this region, even without reductions in ammonia emissions, so the ultimate implication of our findings points toward sulfur dioxide controls to simultaneously reduce both atmosphere sulfate and ammonium concentrations.

Calcium was also a top driver of the relationship between PM_2.5_ and worse visual memory performance. Calcium itself is not known to be neurotoxic at ambient concentrations. It is more plausible as a marker of mineral dust from sources such as road dust resuspension, construction, and cement handling. Notably, traffic-related metals including iron and zinc were not associated with visual memory in our models, suggesting that the calcium signal is not simply capturing non-exhaust vehicle emissions. One possibility is that calcium reflects dust-associated constituents we did not include in our models, such as crystalline silica or biological material. Calcium concentrations in our study area were highest in west Atlanta, where industrial and concrete facilities are located. However, this spatial pattern also overlaps with neighborhood socioeconomic disadvantage, and residual confounding by area-level factors cannot be excluded despite adjustment for race, ethnicity, education level, and ADI in an attempt to account for historical inequities. Our calcium finding contrasts with a recent national Medicare analysis in which calcium contributed negligibly to associations with dementia,^26^ possibly reflecting differences in outcome specificity, spatial resolution, or study population and what calcium as an exposure may represent in our Atlanta-based study population.

Copper was also a top driver of the relationship between PM_2.5_ air pollution and visual memory, with a slight U-shaped association in non-linear models. The most notable urban source of copper found in PM_2.5_ is brake wear. Although there are also some industrial copper emission sources, the high positive correlations between copper and elemental carbon, lead, and zinc in our sample are suggestive of copper as a traffic emission marker. Zhang et al. also identified copper as a key PM_2.5_ component in their analyses of PM_2.5_ as a mixture in relation to dementia diagnosis using Medicare claims data^26^ and this finding aligns with the neyrotoxicology literature suggesting a role of copper dyshomeostasis in AD pathology.^27^ However, an important caveat is that high-volume air samplers powered by copper-brush motors have long been known to contaminate collected samples with copper.^28^ A recent PM2.5 source apportionment in Atlanta identified a copper factor attributed to contamination from a co-located high-volume sampler rather than to an ambient exposure source.^29^

Another PM_2.5_ component with a significant contribution to the total effect of the mixture on visual memory was lead. The relationship between lead exposure and poor visual memory performance was consistent across all concentrations of the exposure. Lead has extensive prior evidence for its negative role in cognition across the lifespan. Sources of atmospheric lead include piston-engine aircraft using leaded aviation fuel, metal smelting and battery recycling, iron and steel production, coal and residual oil combustion, and resuspension of legacy lead deposited in urban soils. Nationally, piston-engine aircraft operating on leaded aviation gasoline are now the largest single source of airborne lead, with concentrations elevated near airports serving these aircraft,^30,31^ as seen in our maps depicting the spatial distribution of atmospheric lead in Atlanta (Figure S4). Lead is a well-established neurotoxicant, and a substantial body of evidence links cumulative lead exposure to poorer cognitive function in adults. Higher bone lead, a marker of cumulative exposure, has been associated with cognitive decline in older adults in multiple studies.^32,33^ Childhood lead exposure has also been linked to lower cognitive ability in adulthood, suggesting effects that persist across the life course.^34^ However, the bulk of evidence comes from biomarkers of total lead burden rather than inhaled ambient lead. Whether exposure to lead in PM_2.5_ at current ambient concentrations contributes meaningfully to the observed association between lead exposure and cognitive decline should be further investigated.

Vanadium, widely used as a tracer for residual oil combustion, such as from oil-fired power plants and industrial boilers, was another trace metal found to significantly contribute to the total effect of PM_2.5_ exposure on visual memory impairment. Experimental studies suggest that vanadium is plausibly neurotoxic. Chronic exposure in mice promoted brain accumulation of α-synuclein, tau, and amyloid-β,^35^ key AD-related neuropathologies, and a recent review noted several studies finding poorer neurobehavioral and cognitive performance in humans in relation to vanadium;^36,37^ This included one study that specifically demonstrated associations between vanadium and visuospatial abilities, in line with our findings.^37^ However, evidence at ambient exposure levels is limited and prior epidemiological studies have not found vanadium in air pollution to be statistically significantly associated with dementia diagnosis.^26,38^ The association between vanadium and visual memory should be interpreted with caution, as it may be driven by the exposure model rather than a true effect of vanadium. Ambient vanadium comes mainly from residual fuel oil combustion, particularly marine vessels, but Atlanta is an inland city without a major port. Within a given year, predicted vanadium in our study area was low and varied little (range 0.26–0.54 ng/m³ in 2010) and was largely uncorrelated with other PM_2.5_ components (|r| ≤ 0.22, except nickel, r = 0.50). Across space and time, however, vanadium was strongly correlated with sulfate (r = 0.80), lead (r = 0.78), and ammonium (r = 0.74). This suggests that most variation in vanadium exposure reflects shared declining trends over time rather than spatial differences. The vanadium association may therefore partly reflect secular trends or other time-varying factors and may not be separable from associations with lead, sulfate, and ammonium.

The association between the PM_2.5_ mixture and visual memory was notably stronger than with global cognition when estimated with WQS and only visual memory was associated with the PM_2.5_ mixture in quantile g-computation models. These findings are perhaps not surprising; although the MoCA tests multiple aspects of cognition, clinically it is used as a screening tool for detecting AD dementia and so there is likely a ceiling effect in our cognitively normal study sample. These findings are supported by prior evidence suggesting that visual memory impairments are most sensitive to underlying early neuropathological changes related to AD, in particular as measured by the immediate recall portion of the Rey Complex Figure Test, as was done in our study; specifically, visual memory has been associated with cerebrospinal fluid (CSF) p-tau and t-tau levels.^6,39^ CSF t-tau reflects general neuronal injury, while p-tau reflects Alzheimer’s-specific tau changes triggered by amyloid. Both biomarkers are useful for detecting Alzheimer’s pathology years before clinical onset. Visual memory has also been found to be associated with cortical amyloid burden and levels of regional tau, in cognitively unimpaired individuals with genetic risk for AD.^40^ The fact that visual memory has previously been associated with underlying AD neuropathology suggests that the associations we found between PM_2.5_ components and visual memory may be reflecting early progression of AD in a younger, cognitively normal cohort.

As with all studies, our study is subject to several limitations. Given the fact that our analytic sample was drawn from an ongoing study that currently has limited follow-up for each participant, we were not able to look at cognitive decline over time in this study. Additionally, although we have information on subjects’ residential history and can estimate long-term and historical exposure to air pollution, we do not have information on personal levels of exposure to ambient PM_2.5_. Thus, our study is susceptible to Berkson error, or error that occurs when true exposure values scatter randomly around assigned exposure values due to individual variation.^41^ Although Berkson error is not predictable in that it may bias estimates either toward or away from the null, prior work suggests that Berkson error results in much smaller biases than classical error, where measured exposure values scatter randomly around true exposure values.^41^ Additionally, the quality of exposure estimation varies for each component. The number of monitoring stations contributing data to the SEDAC air quality models differ for each component. Moreover, the air quality models are national and thus predictions for specific areas like Atlanta may not be as accurate as locally trained models. Furthermore, as mentioned in the results, the CSN underwent a network-wide change in instrumentation, laboratory techniques, and data processing between 2015 and 2018, which resulted in abrupt concentration changes at the time of transition for several trace elements and also led to underestimation of sulfate and potassium between 2016 and 2018.^21^ We also make the assumption here that residential ambient exposure represents actual ambient exposure without accounting for mobility around the residence. For example, if an individual spends the majority of their time at their place of work rather than at their residence, and their place of work has different relative concentrations of PM_2.5_ components, their exposure would be misclassified by using only residential exposure. However, a recent review found that residential address-based exposure and mobility-integrated exposure (which accounts for time at work, commuting, etc.) tend to be highly correlated in most study populations, and five of six identified epidemiological studies in this review found nearly identical health effect estimates comparing the two approaches.^42^ In terms of exposure timing, although we tried to capture an etiologically relevant window, it is possible that there are effects on cognition from air pollution exposure even earlier in life that we are not capturing in this study. Lastly, although we used environmental mixture methods in this study to avoid common pitfalls of single-pollutant models, such as multicollinearity, specific mixture components of interest can be difficult to disentangle even with mixture methods when components are highly correlated. However, as described above with ammonium and sulfate, contextualizing the model output in subject matter knowledge can help with interpretation of results. In addition, in traditional multipollutant regression, correlated exposure measurement error can produce unpredictable bias, including "effect transfer," whereby a poorly-measured pollutant’s true effect is statistically reassigned to a better-measured, correlated co-pollutant.^43^ While WQS regression and quantile g-computation avoid this specific mechanism because they do not estimate component-specific effects conditional on other exposures and instead estimate the joint effect of the mixture increasing by one quantile—a strength of our study—this addresses the bias amplification problem only at the level of the overall mixture effect. Component weights remain susceptible to the same correlated-error dynamics; a precisely measured but non-causal component can still absorb weight disproportionate to its true contribution when correlated with a noisier, causally relevant component, which is likely at play in the case of ammonium and sulfate given the superior predictive performance of SEDAC sulfate models.^13^ Component-specific weights should therefore be interpreted with some caution.

Our study also has several notable strengths. In addition to the above-noted strengths of utilizing mixture models over traditional regression, the use of environmental mixture methods in our study presents other strengths as well. WQS regression constrains component weights to be non-negative and sum to one, while quantile g-computation similarly bounds weights within each effect direction; these constraint yield a numerically stable, bounded decomposition even under high collinearity, avoiding the sign-reversal and inflated variance that render individual coefficients uninterpretable in a traditional multi-pollutant adjusted regression model.^10,11^ Both mixture methods also test a single overall mixture effect with one degree of freedom rather than requiring many correlated coefficients to be independently well-estimated, preserving statistical power for detecting whether the mixture as a whole is associated with the outcome.^10,44^ This approach of testing for a single overall mixture effect also avoids the issue of co-exposure amplification bias which can occur with co-adjustment under certain scenarios in traditional regression models.^45^ Another strength of our study is our use of a cognitively healthy sample that is being assessed at a critical stage when early symptoms might manifest, which allows for an improved ability to capture etiologically relevant exposures for potential early stages of AD and avoid paradoxical associations seen with some exposures that are assessed too close to the time of AD diagnosis, such as the paradoxical findings between body mass index and dementia.^46^ An additional strength of our sample is the relatively large sample size and repeated measures of the outcome. Furthermore, our ability to link historical residential addresses for most participants enabled retrospective assessment of historical PM_2.5_ exposure and allowed us to account for residential mobility over time in exposure assignment. In-person cognitive testing rather than subjective self-reporting of cognitive status reduced measurement error in the outcome and our adjustment for relevant individual-level and spatial confounders allowed us to isolate the effect of PM_2.5_ on cognition.

## Conclusions

This study advances understanding of the relationship between air pollution exposure and cognitive function by demonstrating that PM_2.5_ exposure occurring a decade prior to cognitive assessment is associated with diminished visual memory performance—an early neurocognitive marker of AD—and by identifying specific chemical constituents of PM_2.5_ that may underlie these effects. Distinguishing the specific components within an air pollution mixture that drive adverse health outcomes is essential, as such knowledge enables the development of targeted preventive strategies by identifying relevant emission sources and informing source-specific regulatory interventions.

## Data Availability

Data produced in the present study are not publicly available.

## Acknowledgements

We gratefully acknowledge the research volunteers and staff of the Goizueta Alzheimer’s Disease Research Center at Emory University, and Emory Healthy Brain Study for their participation and contributions, as well as the corresponding funding sources (P30 AG066511 and R01 AG070937, respectively). We would also like to acknowledge Dr. Vishal Midya from the Icahn School of Medicine at Mount Sinai for his thoughtful guidance on our approach to Weighted Quantile Sum regression with repeated measures in this study.

