## Supplemental Tables and Figures for "Beyond PM_2.5_ Mass: Cognitive Function a Decade After Midlife Exposure to Individual PM_2.5_ Components and Trace Elements"

### Supplementary

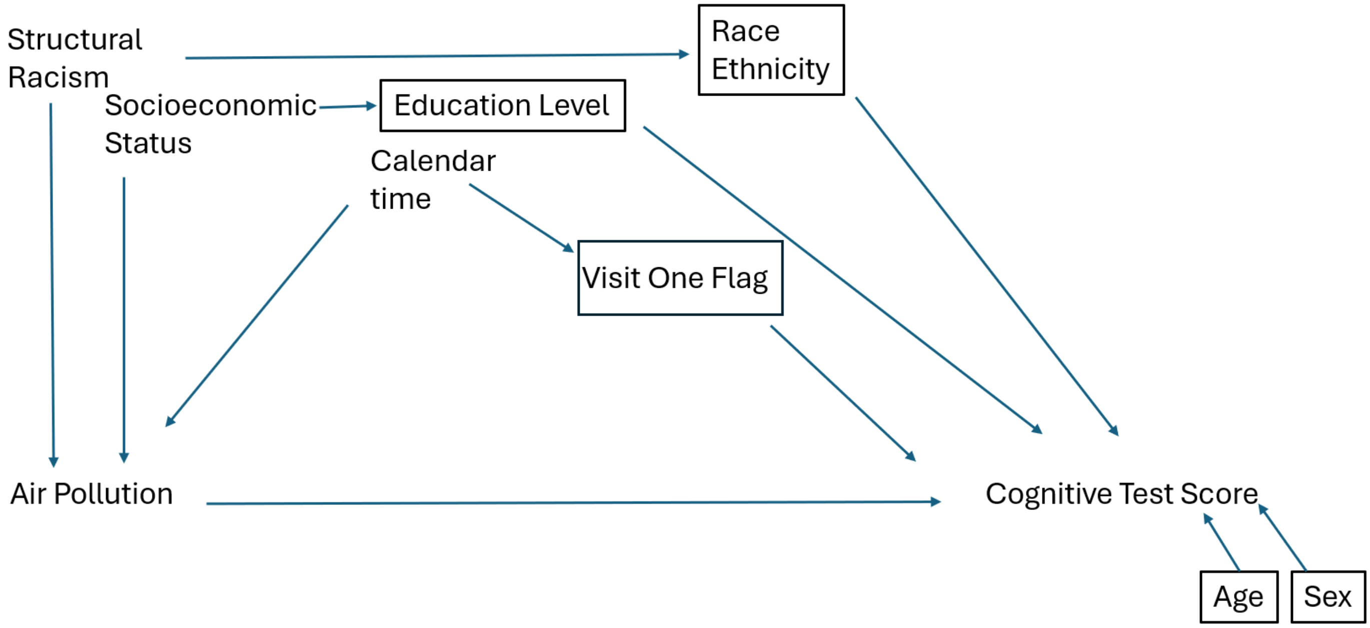


**Figure S1. Directed Acyclic Graph (DAG).** This DAG depicts relationships between exposure mixture, outcome, and covariates included in models.

**Table S1. Exposure distributions among Emory Healthy Brain Study participants across up to five study visits (2016 - 2025) (N = 4,337 person-visits).**

| | Visit 1 (N=2049) | Visit 2 (N=1238) | Visit 3 (N=682) | Visit 4 (N=340) | Visit 5 (N=28) |
|---|---|---|---|---|---|
| **$PM_{2.5}$ Major Components and Trace Elements** | | | | | |
| **$NH_4^+$** | | | | | |
| Mean (SD) | 1.24 (0.295) | 1.12 (0.284) | 1.02 (0.227) | 0.799 (0.126) | 0.719 (0.0666) |
| Median [Q1, Q3] | 1.32 [1.01, 1.47] | 1.19 [0.859, 1.36] | 1.05 [0.809, 1.20] | 0.776 [0.722, 0.850] | 0.692 [0.675, 0.766] |
| [Min, Max] | [0.183, 2.04] | [0.143, 1.82] | [0.442, 1.61] | [0.425, 1.23] | [0.572, 0.886] |
| **$NO_3^-$** | | | | | |
| Mean (SD) | 0.762 (0.205) | 0.715 (0.176) | 0.677 (0.143) | 0.608 (0.0800) | 0.577 (0.0447) |
| Median [Q1, Q3] | 0.743 [0.644, 0.831] | 0.697 [0.612, 0.770] | 0.666 [0.599, 0.723] | 0.595 [0.571, 0.628] | 0.578 [0.568, 0.594] |
| [Min, Max] | [0.192, 2.59] | [0.325, 2.03] | [0.381, 2.06] | [0.386, 1.20] | [0.428, 0.671] |
| **$SO_4^{2-}$** | | | | | |
| Mean (SD) | 3.49 (0.823) | 3.11 (0.729) | 2.78 (0.480) | 2.32 (0.242) | 2.15 (0.0518) |
| Median [Q1, Q3] | 3.68 [2.73, 4.24] | 3.22 [2.40, 3.75] | 2.87 [2.33, 3.18] | 2.25 [2.16, 2.48] | 2.16 [2.12, 2.18] |
| [Min, Max] | [0.374, 4.78] | [0.333, 4.46] | [1.09, 3.90] | [1.08, 3.08] | [2.05, 2.26] |
| **OC** | | | | | |
| Mean (SD) | 2.63 (0.344) | 2.53 (0.319) | 2.48 (0.265) | 2.35 (0.189) | 2.30 (0.182) |
| Median [Q1, Q3] | 2.66 [2.41, 2.88] | 2.55 [2.35, 2.75] | 2.49 [2.32, 2.65] | 2.35 [2.25, 2.45] | 2.30 [2.23, 2.43] |

| | | | | | |
|---|---|---|---|---|---|
| [Min, Max] | [0.887, 4.05] | [0.853, 3.34] | [1.11, 3.61] | [1.42, 2.92] | [1.64, 2.51] |
| **EC** | | | | | |
| Mean (SD) | 0.762 (0.171) | 0.737 (0.169) | 0.707 (0.157) | 0.664 (0.134) | 0.678 (0.110) |
| Median [Q1, Q3] | 0.760 [0.649, 0.868] | 0.731 [0.619, 0.844] | 0.714 [0.602, 0.815] | 0.681 [0.579, 0.758] | 0.698 [0.654, 0.756] |
| [Min, Max] | [0.125, 1.60] | [0.146, 1.45] | [0.305, 1.34] | [0.286, 1.04] | [0.346, 0.820] |
| **Br** | | | | | |
| Mean (SD) | 3.21 (0.227) | 3.19 (0.225) | 3.14 (0.197) | 3.16 (0.204) | 3.21 (0.182) |
| Median [Q1, Q3] | 3.22 [3.09, 3.36] | 3.19 [3.06, 3.32] | 3.13 [3.02, 3.26] | 3.16 [3.04, 3.29] | 3.24 [3.08, 3.35] |
| [Min, Max] | [1.10, 3.98] | [0.766, 3.83] | [2.29, 4.11] | [2.20, 3.69] | [2.86, 3.64] |
| **Ca** | | | | | |
| Mean (SD) | 35.1 (6.63) | 34.1 (6.67) | 33.6 (6.58) | 31.7 (6.55) | 29.7 (2.74) |
| Median [Q1, Q3] | 33.8 [31.8, 36.2] | 32.9 [30.8, 35.2] | 32.6 [30.5, 34.7] | 30.5 [28.7, 32.7] | 29.5 [28.1, 30.1] |
| [Min, Max] | [23.6, 122] | [22.9, 120] | [23.7, 121] | [24.5, 121] | [27.1, 42.0] |
| **Cu** | | | | | |
| Mean (SD) | 3.71 (0.924) | 3.70 (0.949) | 3.66 (0.963) | 3.40 (0.848) | 3.38 (0.825) |
| Median [Q1, Q3] | 3.86 [3.27, 4.31] | 3.82 [3.22, 4.35] | 3.79 [3.14, 4.32] | 3.48 [3.07, 3.95] | 3.49 [3.12, 3.78] |
| [Min, Max] | [0.256, 7.95] | [0.433, 6.84] | [0.809, 6.70] | [0.739, 6.39] | [0.848, 5.22] |
| **Fe** | | | | | |
| Mean (SD) | 70.3 (13.4) | 69.7 (13.3) | 68.9 (13.1) | 67.2 (12.4) | 67.2 (9.83) |
| Median [Q1, Q3] | 69.5 [62.0, 77.2] | 69.1 [61.0, 77.0] | 68.7 [60.3, 76.0] | 68.0 [58.8, 73.9] | 70.3 [64.4, 72.7] |
| [Min, Max] | [22.6, 149] | [23.2, 144] | [32.1, 142] | [34.0, 140] | [40.1, 83.8] |
| **Pb** | | | | | |
| Mean (SD) | 2.36 (0.759) | 2.00 (0.550) | 1.72 (0.348) | 1.49 (0.220) | 1.36 (0.175) |
| Median [Q1, Q3] | 2.34 [1.66, 2.97] | 1.95 [1.52, 2.43] | 1.67 [1.45, 1.92] | 1.46 [1.35, 1.59] | 1.35 [1.24, 1.41] |
| [Min, Max] | [0.671, 5.27] | [0.673, 4.57] | [1.06, 3.48] | [1.05, 2.45] | [1.11, 1.81] |
| **Ni** | | | | | |
| Mean (SD) | 0.648 (0.209) | 0.609 (0.211) | 0.565 (0.186) | 0.480 (0.119) | 0.456 (0.0595) |
| Median [Q1, Q3] | 0.655 [0.535, 0.736] | 0.600 [0.490, 0.707] | 0.557 [0.469, 0.659] | 0.480 [0.433, 0.521] | 0.458 [0.421, 0.515] |
| [Min, Max] | [0.0422, 5.39] | [0.0482, 5.07] | [0.0874, 3.99] | [0.0762, 1.98] | [0.325, 0.536] |
| **K** | | | | | |
| Mean (SD) | 64.2 (4.56) | 63.5 (4.70) | 62.5 (4.28) | 61.2 (3.96) | 60.1 (2.41) |
| Median [Q1, Q3] | 64.2 [61.6, 66.7] | 63.2 [60.9, 66.1] | 62.5 [60.5, 64.4] | 61.1 [59.4, 62.8] | 60.5 [58.6, 61.6] |
| [Min, Max] | [33.7, 120] | [32.5, 110] | [41.1, 111] | [47.5, 103] | [52.1, 64.0] |
| **Si** | | | | | |
| Mean (SD) | 105 (13.6) | 102 (13.3) | 102 (13.3) | 97.2 (14.2) | 96.1 (8.27) |
| Median [Q1, Q3] | 106 [99.2, 111] | 102 [95.4, 107] | 102 [95.0, 107] | 95.5 [90.2, 101] | 94.7 [91.6, 97.4] |
| [Min, Max] | [48.0, 315] | [47.3, 303] | [49.0, 310] | [67.2, 297] | [85.5, 126] |
| **V** | | | | | |
| Mean (SD) | 0.910 (0.463) | 0.730 (0.389) | 0.511 (0.211) | 0.371 (0.0937) | 0.360 (0.0336) |

| | | | | | |
|---|---|---|---|---|---|
| Median [Q1, Q3] | 1.03 [0.438, 1.26] | 0.684 [0.369, 1.02] | 0.442 [0.360, 0.640] | 0.356 [0.335, 0.379] | 0.349 [0.339, 0.374] |
| [Min, Max] | [0.0583, 4.20] | [0.0860, 3.59] | [0.275, 2.12] | [0.277, 1.26] | [0.301, 0.446] |
| **Zn** | | | | | |
| Mean (SD) | 9.07 (2.25) | 8.59 (2.08) | 8.15 (1.83) | 7.64 (1.53) | 7.48 (1.60) |
| Median [Q1, Q3] | 8.97 [7.57, 10.3] | 8.46 [7.21, 9.91] | 7.97 [7.08, 9.36] | 7.44 [6.81, 8.70] | 7.70 [6.72, 8.60] |
| [Min, Max] | [2.00, 27.8] | [1.91, 25.9] | [2.26, 20.1] | [2.91, 13.9] | [2.61, 10.2] |

* N represents person-visits with available data for at least one cognitive test.

** Concentrations of the five $PM_{2.5}$ major components ($NH_4^+$, $NO_3^-$, $SO_4^{2-}$, OC, and EC) are expressed in micrograms per cubic meter ($\mu g/m^3$), whereas trace element concentrations are expressed in nanograms per cubic meter ($ng/m^3$). All air pollution variables represent 5-year average exposures assessed within a 10-year exposure window preceding cognitive testing

*** ADI = Area Deprivation Index; $PM_{2.5}$ = fine particulate matter with diameters that are generally 2.5 micrometers and smaller

**Table S2. Statistics of cognitive outcomes and $PM_{2.5}$ related exposure for 340 Emory Healthy Brain Study participants with at least four visits (2016 - 2025).**

| (N=340) | Visit 1 | Visit 2 | Visit 3 | Visit 4 |
|---|---|---|---|---|
| **Age & Cognitive Outcomes** | | | | |
| **Age** | | | | |
| Mean (SD) | 62.8 (6.64) | 64.9 (6.64) | 66.8 (6.66) | 69.1 (6.63) |
| Median [Q1, Q3] | 63.3 [57.3, 68.2] | 65.3 [59.5, 70.1] | 67.3 [61.3, 72.1] | 69.7 [63.8, 74.4] |
| [Min, Max] | [45.2, 76.0] | [47.4, 78.4] | [49.2, 80.0] | [51.7, 82.4] |
| **Global Cognition (Montreal Cognitive Assessment)** | | | | |
| Median [Q1, Q3] | 27.0 [26.0, 29.0] | 28.0 [26.0, 29.0] | 28.0 [27.0, 29.0] | 28.0 [26.0, 29.0] |
| [Min, Max] | [20.0, 30.0] | [20.0, 30.0] | [21.0, 30.0] | [18.0, 30.0] |
| Missing | 1 (0.3%) | 1 (0.3%) | 2 (0.6%) | 1 (0.3%) |
| **Visual Memory (Rey Complex Figure Test Immediate Recall)** | | | | |
| Median [Q1, Q3] | 18.0 [13.5, 22.5] | 21.0 [15.5, 25.0] | 21.8 [16.5, 26.0] | 21.5 [16.5, 26.0] |
| [Min, Max] | [0, 34.0] | [2.00, 34.0] | [3.00, 35.0] | [3.00, 35.0] |
| Missing | 4 (1.2%) | 3 (0.9%) | 6 (1.8%) | 5 (1.5%) |
| **$PM_{2.5}$ Main Components and Trace Elements** | | | | |
| **$NH_4^+$** | | | | |
| Mean (SD) | 1.45 (0.171) | 1.36 (0.156) | 1.16 (0.158) | 0.799 (0.126) |
| Median [Q1, Q3] | 1.47 [1.39, 1.53] | 1.37 [1.28, 1.43] | 1.18 [1.09, 1.25] | 0.776 [0.722, 0.850] |
| [Min, Max] | [0.363, 1.92] | [0.555, 1.82] | [0.509, 1.61] | [0.425, 1.23] |
| **$NO_3^-$** | | | | |
| Mean (SD) | 0.845 (0.199) | 0.776 (0.164) | 0.712 (0.129) | 0.608 (0.0800) |
| Median [Q1, Q3] | 0.820 [0.765, 0.876] | 0.757 [0.712, 0.810] | 0.703 [0.664, 0.742] | 0.595 [0.571, 0.628] |
| [Min, Max] | [0.445, 2.08] | [0.429, 1.92] | [0.386, 1.56] | [0.386, 1.20] |

| | | | | |
|---|---|---|---|---|
| **$SO_4^{2-}$** | | | | |
| Mean (SD) | 4.20 (0.431) | 3.78 (0.375) | 3.10 (0.332) | 2.32 (0.242) |
| Median [Q1, Q3] | 4.29 [4.18, 4.38] | 3.78 [3.65, 4.02] | 3.11 [2.95, 3.32] | 2.25 [2.16, 2.48] |
| [Min, Max] | [0.657, 4.64] | [1.12, 4.34] | [1.09, 3.81] | [1.08, 3.08] |
| **OC** | | | | |
| Mean (SD) | 2.84 (0.301) | 2.71 (0.274) | 2.59 (0.230) | 2.35 (0.189) |
| Median [Q1, Q3] | 2.87 [2.73, 3.05] | 2.75 [2.57, 2.89] | 2.61 [2.47, 2.74] | 2.35 [2.25, 2.45] |
| [Min, Max] | [1.60, 3.48] | [1.58, 3.34] | [1.54, 3.15] | [1.42, 2.92] |
| **EC** | | | | |
| Mean (SD) | 0.821 (0.160) | 0.805 (0.155) | 0.745 (0.148) | 0.664 (0.134) |
| Median [Q1, Q3] | 0.831 [0.727, 0.922] | 0.819 [0.712, 0.903] | 0.761 [0.655, 0.839] | 0.681 [0.579, 0.758] |
| [Min, Max] | [0.332, 1.48] | [0.358, 1.45] | [0.305, 1.34] | [0.286, 1.04] |
| **Br** | | | | |
| Mean (SD) | 3.28 (0.229) | 3.24 (0.213) | 3.12 (0.177) | 3.16 (0.204) |
| Median [Q1, Q3] | 3.30 [3.19, 3.41] | 3.24 [3.13, 3.36] | 3.11 [3.01, 3.24] | 3.16 [3.04, 3.29] |
| [Min, Max] | [1.63, 3.71] | [1.98, 3.83] | [2.29, 3.63] | [2.20, 3.69] |
| **Ca** | | | | |
| Mean (SD) | 36.6 (7.51) | 35.5 (7.21) | 34.6 (6.37) | 31.7 (6.55) |
| Median [Q1, Q3] | 34.6 [33.3, 37.0] | 33.9 [32.3, 35.7] | 33.3 [31.9, 35.2] | 30.5 [28.7, 32.7] |
| [Min, Max] | [25.8, 122] | [24.5, 120] | [23.7, 121] | [24.5, 121] |
| **Cu** | | | | |
| Mean (SD) | 3.76 (0.856) | 3.99 (0.917) | 3.93 (0.944) | 3.40 (0.848) |
| Median [Q1, Q3] | 3.91 [3.43, 4.29] | 4.16 [3.56, 4.55] | 4.04 [3.50, 4.55] | 3.48 [3.07, 3.95] |
| [Min, Max] | [0.782, 6.56] | [0.844, 6.48] | [0.809, 6.61] | [0.739, 6.39] |
| **Fe** | | | | |
| Mean (SD) | 71.9 (13.1) | 72.3 (12.8) | 70.5 (12.3) | 67.2 (12.4) |
| Median [Q1, Q3] | 72.2 [63.4, 78.2] | 73.4 [63.8, 79.1] | 71.6 [62.9, 77.2] | 68.0 [58.8, 73.9] |
| [Min, Max] | [34.5, 144] | [37.1, 144] | [37.6, 142] | [34.0, 140] |
| **Pb** | | | | |
| Mean (SD) | 3.07 (0.472) | 2.48 (0.368) | 1.87 (0.338) | 1.49 (0.220) |
| Median [Q1, Q3] | 3.06 [2.82, 3.36] | 2.48 [2.26, 2.68] | 1.83 [1.65, 2.10] | 1.46 [1.35, 1.59] |
| [Min, Max] | [1.42, 5.27] | [1.30, 4.57] | [1.14, 3.48] | [1.05, 2.45] |
| **Ni** | | | | |
| Mean (SD) | 0.716 (0.286) | 0.708 (0.266) | 0.632 (0.216) | 0.480 (0.119) |
| Median [Q1, Q3] | 0.713 [0.650, 0.770] | 0.706 [0.644, 0.764] | 0.637 [0.567, 0.696] | 0.480 [0.433, 0.521] |
| [Min, Max] | [0.143, 5.39] | [0.102, 5.07] | [0.0874, 3.99] | [0.0762, 1.98] |
| **K** | | | | |
| Mean (SD) | 65.9 (5.05) | 65.6 (4.72) | 63.4 (4.42) | 61.2 (3.96) |

| | | | | |
|---|---|---|---|---|
| Median [Q1, Q3] | 65.9 [63.5, 67.8] | 65.7 [63.2, 67.5] | 63.3 [61.3, 65.1] | 61.1 [59.4, 62.8] |
| [Min, Max] | [42.5, 120] | [41.1, 110] | [45.2, 111] | [47.5, 103] |
| **Si** | | | | |
| Mean (SD) | 110 (15.5) | 106 (15.0) | 106 (14.5) | 97.2 (14.2) |
| Median [Q1, Q3] | 109 [106, 113] | 105 [100, 109] | 104 [99.9, 109] | 95.5 [90.2, 101] |
| [Min, Max] | [54.5, 315] | [50.1, 303] | [52.4, 310] | [67.2, 297] |
| **V** | | | | |
| Mean (SD) | 1.29 (0.278) | 1.07 (0.264) | 0.614 (0.216) | 0.371 (0.0937) |
| Median [Q1, Q3] | 1.28 [1.19, 1.34] | 1.04 [0.951, 1.18] | 0.556 [0.467, 0.748] | 0.356 [0.335, 0.379] |
| [Min, Max] | [0.438, 4.20] | [0.362, 3.59] | [0.290, 2.12] | [0.277, 1.26] |
| **Zn** | | | | |
| Mean (SD) | 10.1 (2.23) | 9.55 (2.05) | 8.48 (1.77) | 7.64 (1.53) |
| Median [Q1, Q3] | 9.70 [8.98, 11.4] | 9.19 [8.49, 10.7] | 8.19 [7.49, 9.64] | 7.44 [6.81, 8.70] |
| [Min, Max] | [3.30, 27.8] | [3.53, 25.9] | [3.15, 20.1] | [2.91, 13.9] |

* All 340 people have four visits with at least one cognitive test available on each visit.

** Concentrations of the five $PM_{2.5}$ major components ($NH_4^+$, $NO_3^-$, $SO_4^{2-}$, OC, and EC) are expressed in micrograms per cubic meter ($\mu g/m^3$), whereas trace element concentrations are expressed in nanograms per cubic meter ($ng/m^3$). All air pollution variables represent 5-year average exposures assessed within a 10-year exposure window preceding cognitive testing

*** $PM_{2.5}$ = fine particulate matter with diameters that are generally 2.5 micrometers and smaller

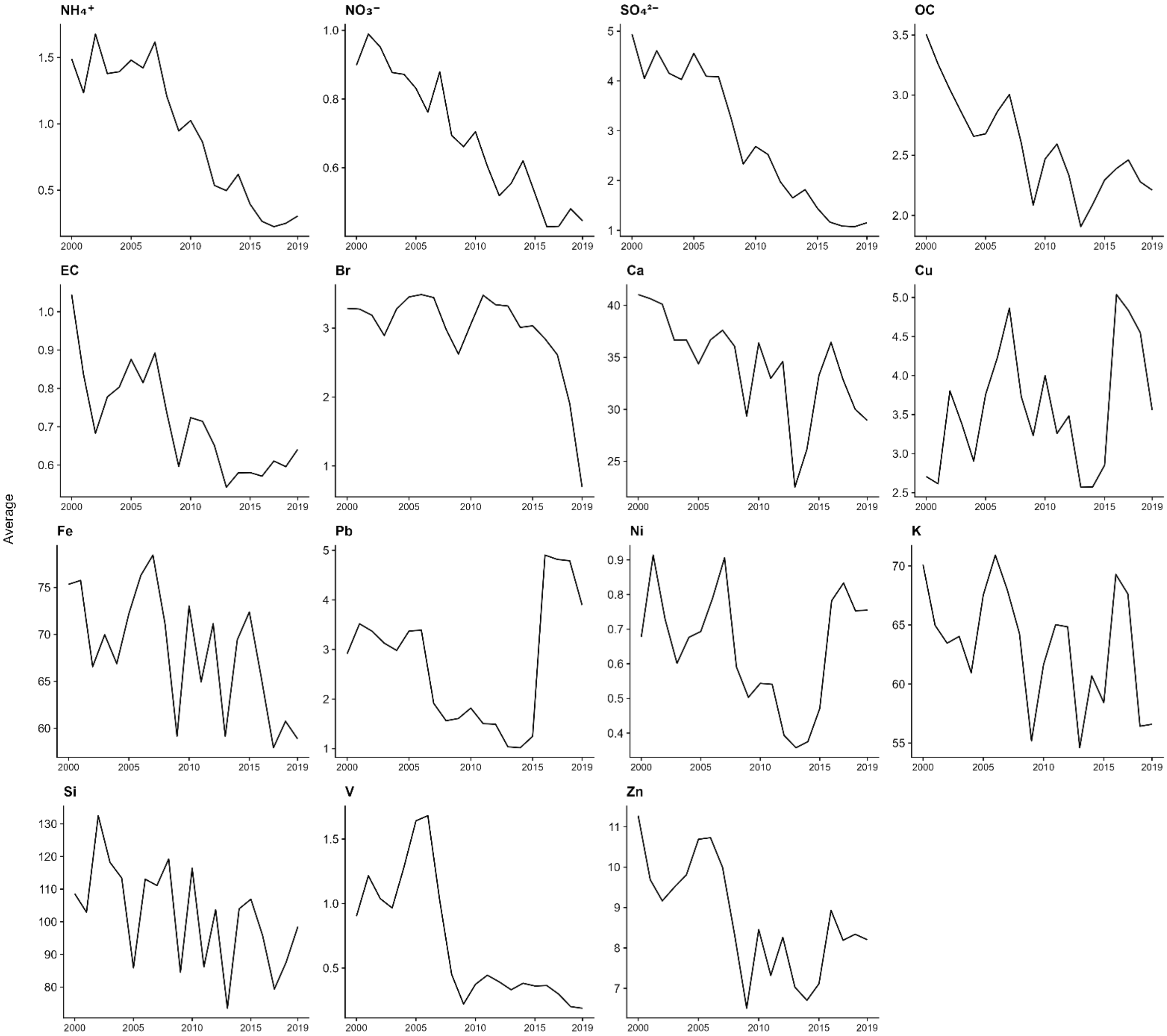



**Figure S2. Annual exposure average of $PM_{2.5}$ major components and trace elements in EHBS.** Time trend of annual exposure average for 15 $PM_{2.5}$ major components and trace elements from 2000 to 2019 among 2,049 EHBS participants. Concentrations of the five major $PM_{2.5}$ major components ($\boldsymbol{NH_4^+}$, $\boldsymbol{NO_3^-}$, $\boldsymbol{SO_4^{2-}}$, OC, and EC) are expressed in micrograms per cubic meter ($\mu g/m^3$), whereas trace element concentrations are expressed in nanograms per cubic meter ($ng/m^3$). Exposure estimates are available for all participants across all study years, enabling complete longitudinal coverage. $PM_{2.5}$ = fine particulate matter with diameters that are generally 2.5 micrometers and smaller; EHBS = Emory Healthy Brain Study

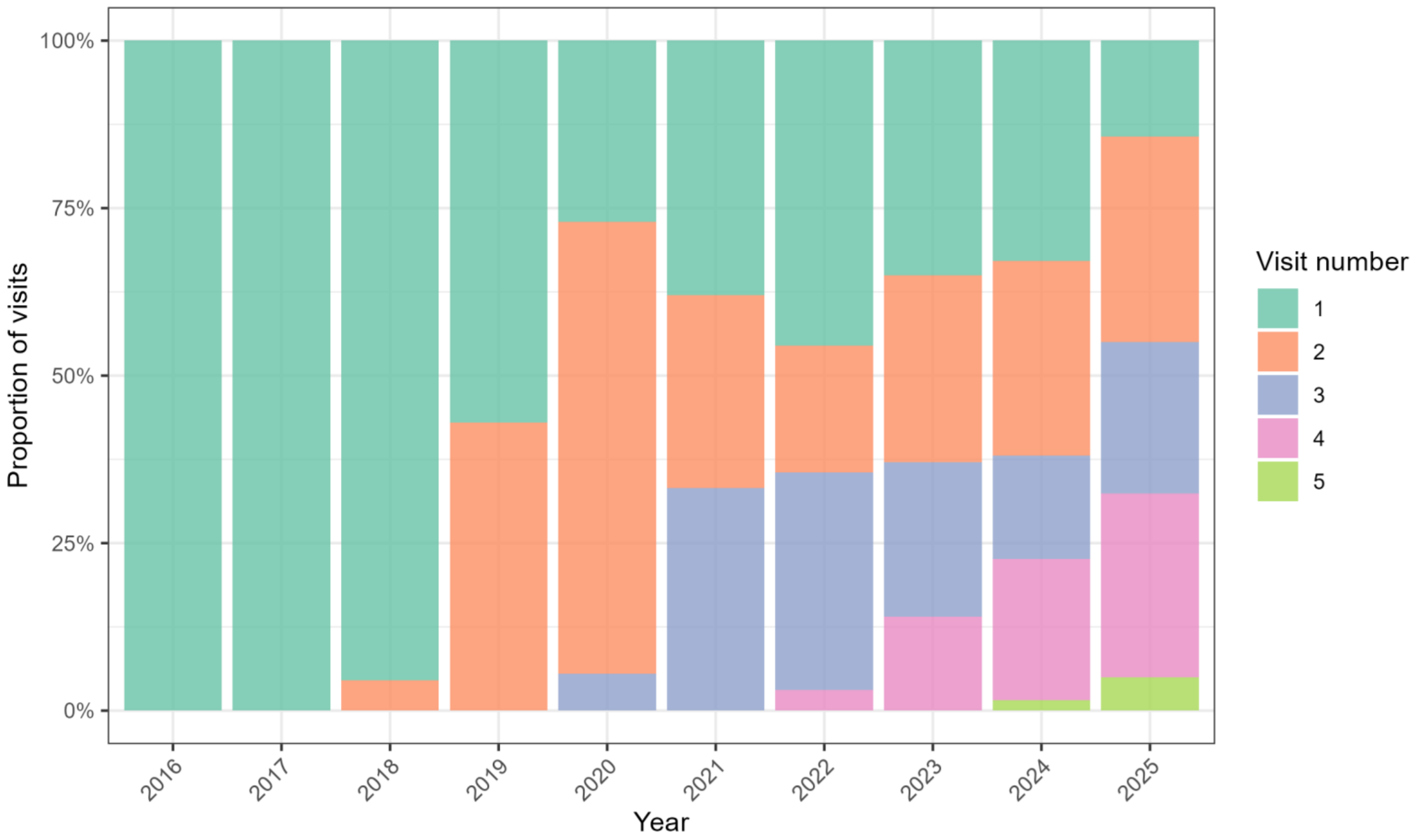


**Figure S3. Distribution of number of visits for study population.** Stacked bars show, for each calendar year from 2016 to 2025, the proportion of study visits corresponding to each visit number (1–5), based on 4,337 visits from 2,049 EHBS participants. EHBS = Emory Healthy Brain Study

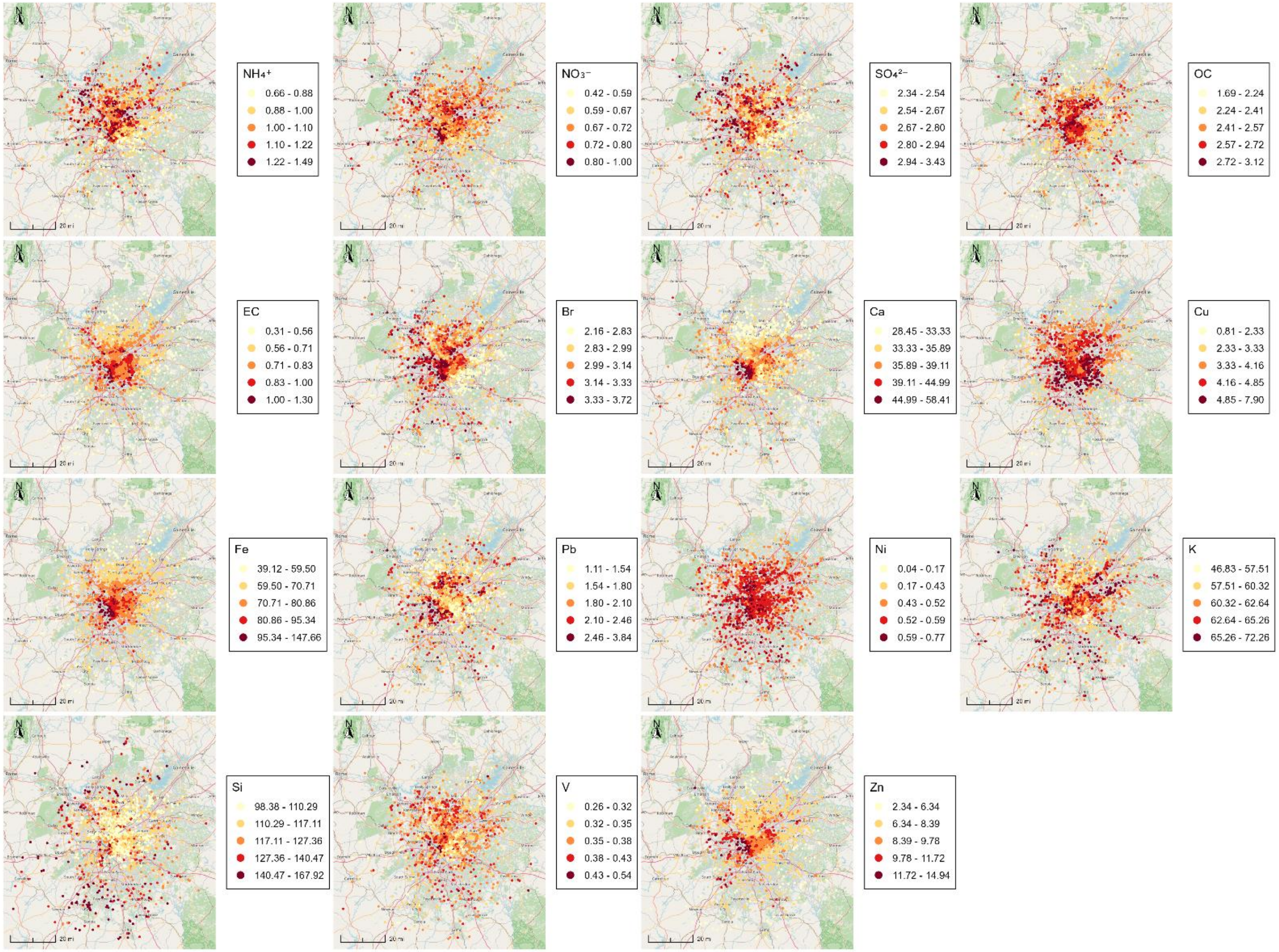


**Figure S1. Spatial distribution of $PM_{2.5}$ Major Components and Trace Elements in Metro Atlanta Area (2010).** The figure presents point-based spatial distributions of annual average concentrations of 15 $PM_{2.5}$ major components and trace elements among 1,904 EHBS participants residing in the Metro Atlanta area in 2010. The year 2010 was selected because it represents the midpoint of the exposure years included in the analysis. Residential locations were projected to Web Mercator (EPSG:3857) for visualization. Concentrations of the five $PM_{2.5}$ major components ($\boldsymbol{NH_4^+}$, $\boldsymbol{NO_3^-}$, $\boldsymbol{SO_4^{2-}}$, OC, and EC) are expressed in micrograms per cubic meter ($\mu g/m^3$), whereas trace element concentrations are expressed in nanograms per cubic meter ($ng/m^3$). All concentrations are classified into five groups using the Jenks natural breaks optimization method. $PM_{2.5}$ = fine particulate matter with diameters that are generally 2.5 micrometers and smaller; EHBS = Emory Healthy Brain Study

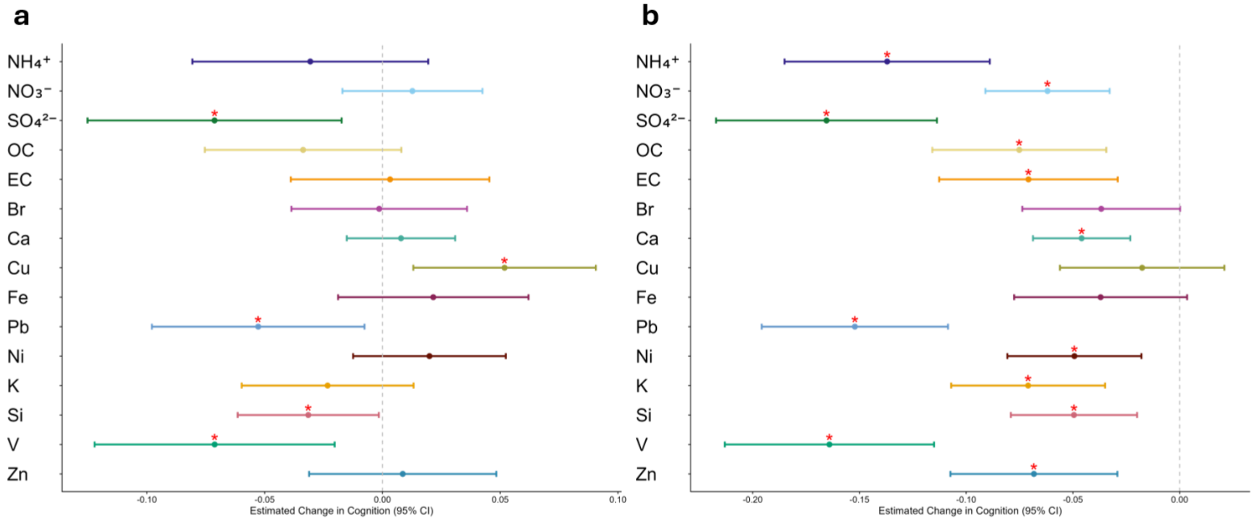


**Figure S5. Single pollutant model of $PM_{2.5}$ components and trace elements on cognitive scores.** Forest plots of single effect estimate for each $PM_{2.5}$ major component and trace element on global cognition (a; MoCA; 4,311 records from 2,041 EHBS participants) and visual memory (b; RCFT IR; 4,261 records from 2,033 EHBS participants, respectively. All associations were estimated using linear mixed models, adjusting for sex, race, age, ethnicity, educational level, national ADI rank, and whether the visit was the participant's first, and accounting for repeated measures within individuals. Effect estimates represent a standard deviation change in cognition test score per interquartile range (IQR) increase in exposure. All air pollution variables represent 5-year average exposure window assessed 10 years prior to cognitive testing**.** $PM_{2.5}$ = fine particulate matter with a diameter of 2.5 micrometers and smaller; EHBS = Emory Healthy Brain Study; MoCA = Montreal Cognitive Assessment; RCFT IR= Rey Complex Figure Test Immediate Recall

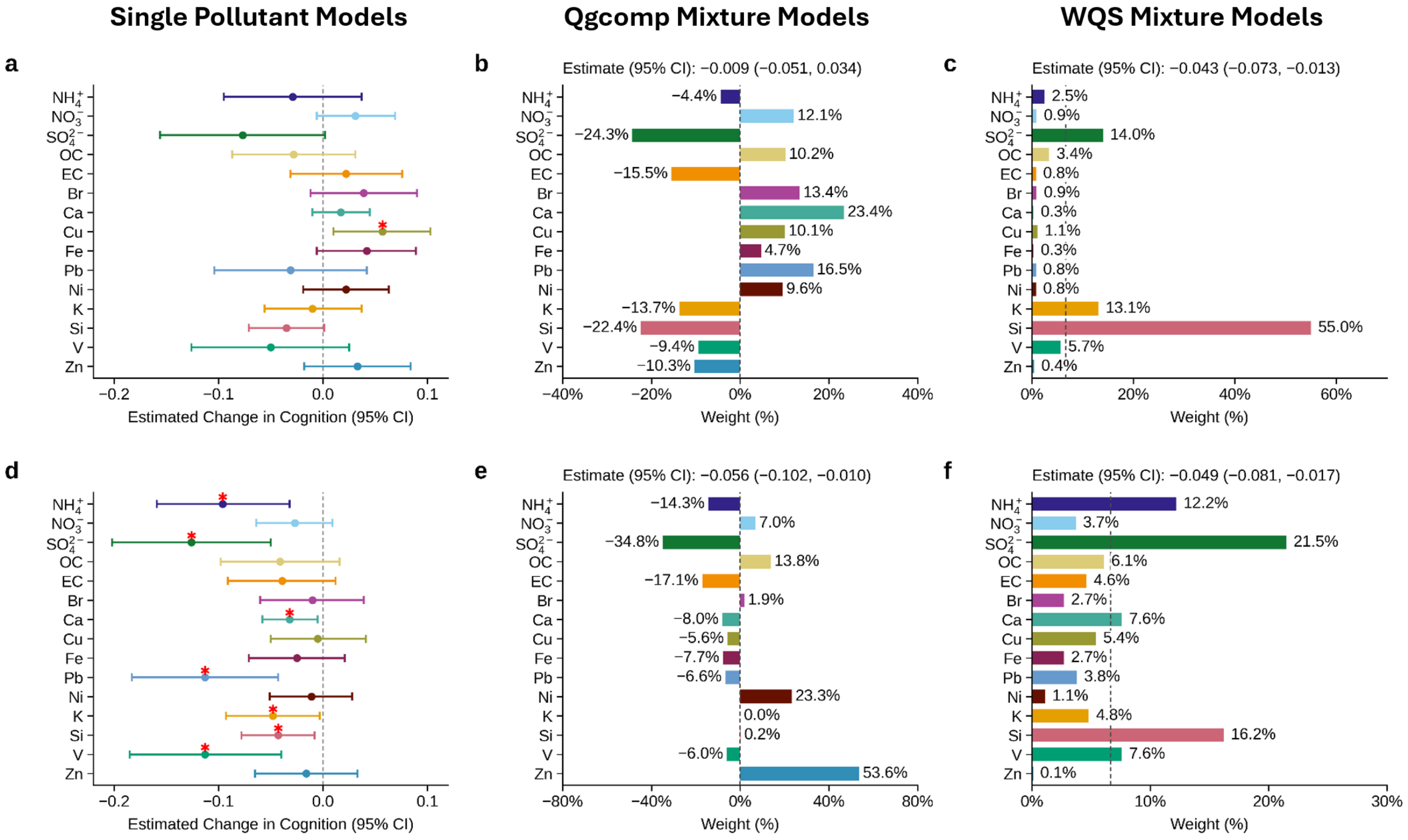


**Figure S6. Baseline models of single pollutant and mixture effects of $PM_{2.5}$ components and trace elements on cognitive scores.** Forest plots of single pollutant effect estimates and weight plots of mixture effect estimate showing the association between PM2.5 major components and trace element and the participants’ test score for global cognition (a-c; MoCA; n=2,033) and visual memory (d-f; RCFT IR; n=2,016). All associations were estimated using linear mixed models (a, d,), Qgcomp (b, e) and WQS (c, f), adjusting for sex, race, age, ethnicity, educational level, and national ADI rank. Effect estimates represent changes in cognition per interquartile range (IQR) increase in exposure for single pollutant models. All Qgcomp models were fitted with 200 bootstrap samples (b = 200). All WQS models were fitted using repeated holdout validation (rh = 100) with 100 bootstrap samples (b = 100). The dashed line indicates the WQS statistical significance threshold (0.067), defined as the reciprocal of the number of mixture components. Mixture variables were categorized into quintiles ($q = 5$) for both Qgcomp and WQS, so the total effect is interpreted as standard deviation increase in the outcome per quintile increase in all exposures simultaneously. All air pollution variables represent 5-year average exposure window assessed 10 years prior to cognitive testing. $PM_{2.5}$ = fine particulate matter with a diameter of 2.5 micrometers and smaller; EHBS = Emory Healthy Brain Study; MoCA = Montreal Cognitive Assessment; RCFT IR= Rey Complex Figure Test Immediate Recall

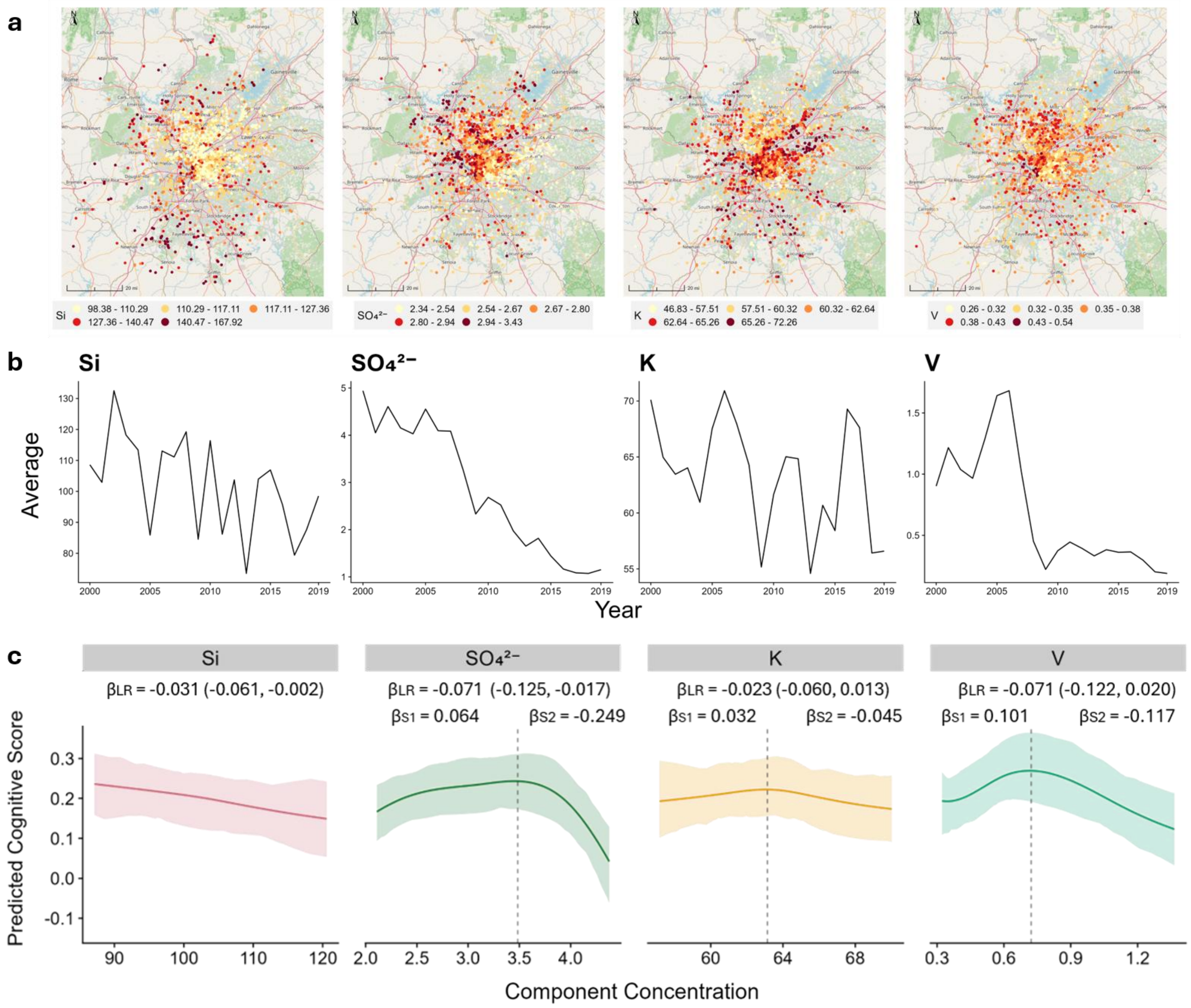

**Figure S7. Secondary analysis for significant $PM_{2.5}$ components and trace elements associated with global cognition identified by WQS regression.** (a) Spatial distributions of 3 $PM_{2.5}$ components and trace elements identified by WQS regression among 1,904 EHBS participants residing in the Metro Atlanta area in 2010. The year 2010 was selected because it represents the midpoint of the exposure years included in the analysis. Residential locations were projected to Web Mercator (EPSG:3857) for visualization. Concentrations were classified into five groups using the Jenks natural breaks optimization method. (b) Temporal trends in annual average exposure levels of the 3 identified components among 2,049 EHBS participants from 2000 to 2019. Exposure estimates were available for all participants across all study years, providing complete longitudinal coverage. (c) Dose–response curves for 4 significant global cognition–exposure associations among 2,041 EHBS participants with MoCA assessments were estimated using restricted cubic spline models (df = 4), corresponding to the median optimal degrees of freedom selected by Akaike information criterion. Estimates and 95% confidence intervals from single-pollutant models are shown in each panel. Dashed lines indicate turning points, and segment-specific mean slopes are annotated. Turning points were identified as locations with the largest absolute changes in local slopes, subject to a minimum separation of 10% of the exposure range to ensure distinct inflection regions. Concentrations of the $PM_{2.5}$ major component ($\boldsymbol{SO_4^{2-}}$) are expressed in micrograms per cubic meter ($\mu g/m^3$), whereas trace element concentrations are expressed in nanograms per cubic meter ($ng/m^3$). $PM_{2.5}$ = fine particulate matter with a diameter of 2.5 micrometers and smaller WQS = Weighted Quantile Sum regression; MoCA = Montreal Cognitive Assessment; EHBS = Emory Healthy Brain Study

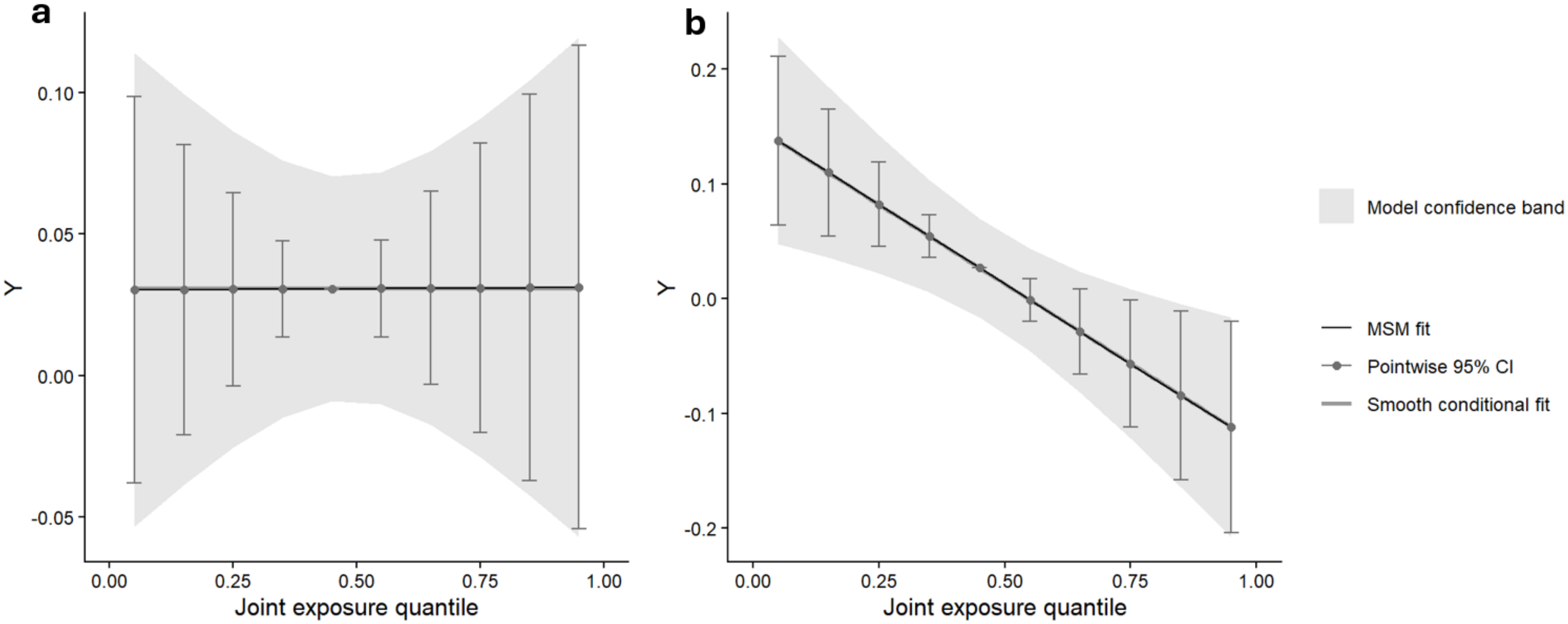


**Figure S8. Assessment of Nonlinear Associations between $PM_{2.5}$ Component Mixtures and Cognitive Outcomes using Qgcomp Generalized Estimating Equation Models.** The figures show the results for global cognition (a; MoCA; 4,311 records from 2,041 EHBS participants) and visual memory (b; RCFT IR; 4,261 records from 2,033 EHBS participants). The x-axis represents the quantile-based mixture index, and the solid line indicates the estimated overall mixture effect across mixture quantiles. Shaded areas represent 95% confidence intervals. All associations were estimated using Qgcomp with a fourth-degree polynomial term (degree = 4) to evaluate potential nonlinear mixture effects, adjusting for sex, race, age, ethnicity, educational level, and national ADI rank, and whether the visit was the participant's first, with a random intercept for individuals. All Qgcomp models were fitted with 200 bootstrap samples (b = 200). The mixture variables were ranked into deciles (q = 10). Positive weights indicate components contributing to higher cognitive scores, whereas negative weights indicate components contributing to lower cognitive scores, consistent with better and worse cognitive performance, respectively. All air pollution exposures represent 5-year average concentrations within a 10-year exposure window preceding cognitive assessment. PM2.5 = fine particulate matter with diameters that are generally 2.5 micrometers and smaller; Qgcomp = Quantile G-Computation; EHBS = Emory Healthy Brain Study; MoCA = Montreal Cognitive Assessment; RCFT IR= Rey Complex Figure Test Immediate Recall

**Table S3. Statistics of cognitive outcomes and $PM_{2.5}$ related exposure for 1487 Emory Healthy Brain Study participants with LexisNexis records (2016 - 2025).**

| | Visit 1<br>(N=1487) | Visit 2<br>(N=1107) | Visit 3<br>(N=614) | Visit 4<br>(N=305) | Visit 5<br>(N=25) |
| --- | --- | --- | --- | --- | --- |
| **Sex** | | | | | |
| Male | 477 (32.1%) | 365 (33.0%) | 185 (30.1%) | 87 (28.5%) | 4 (16.0%) |
| Female | 1010 (67.9%) | 742 (67.0%) | 429 (69.9%) | 218 (71.5%) | 21 (84.0%) |
| **Age** | | | | | |
| Mean (SD) | 63.0 (6.68) | 65.7 (6.67) | 67.4 (6.77) | 68.9 (6.57) | 70.8 (5.94) |
| Median [Q1, Q3] | 63.2 [57.6, 68.5] | 65.8 [60.6, 70.9] | 67.8 [61.9, 72.6] | 69.3 [63.6, 74.3] | 72.6 [66.8, 74.7] |
| [Min, Max] | [45.2, 75.8] | [47.4, 81.4] | [49.2, 83.6] | [51.7, 81.8] | [56.8, 79.3] |
| **Race** | | | | | |
| White | 1244 (83.7%) | 959 (86.6%) | 552 (89.9%) | 279 (91.5%) | 19 (76.0%) |
| Black | 243 (16.3%) | 148 (13.4%) | 62 (10.1%) | 26 (8.5%) | 6 (24.0%) |
| **Ethnicity** | | | | | |
| Not Hispanic | 1442 (97.0%) | 1076 (97.2%) | 603 (98.2%) | 298 (97.7%) | 24 (96.0%) |
| Hispanic | 45 (3.0%) | 31 (2.8%) | 11 (1.8%) | 7 (2.3%) | 1 (4.0%) |
| **Educational Level** | | | | | |
| High School degree | 35 (2.4%) | 23 (2.1%) | 14 (2.3%) | 7 (2.3%) | 2 (8.0%) |
| College degree | 787 (52.9%) | 569 (51.4%) | 312 (50.8%) | 147 (48.2%) | 14 (56.0%) |
| Graduate degree | 665 (44.7%) | 515 (46.5%) | 288 (46.9%) | 151 (49.5%) | 9 (36.0%) |
| **ADI National Rank** | | | | | |
| Mean (SD) | 31.5 (21.1) | 31.0 (20.8) | 30.7 (20.8) | 30.1 (21.0) | 34.9 (20.0) |
| Median [Q1, Q3] | 27.0 [14.0, 45.0] | 27.0 [14.0, 44.0] | 26.0 [14.0, 44.0] | 24.0 [13.0, 44.0] | 32.0 [21.0, 44.0] |
| [Min, Max] | [1.00, 97.0] | [1.00, 96.0] | [1.00, 96.0] | [2.00, 95.0] | [3.00, 74.0] |
| **Original Cognitive Scores** | | | | | |
| **Global Cognition (Montreal Cognitive Assessment)** | | | | | |
| Median [Q1, Q3] | 27.0 [25.0, 28.0] | 27.0 [26.0, 29.0] | 28.0 [26.0, 29.0] | 28.0 [26.0, 29.0] | 26.0 [26.0, 28.0] |
| [Min, Max] | [17.0, 30.0] | [16.0, 30.0] | [11.0, 30.0] | [18.0, 30.0] | [22.0, 30.0] |
| Missing | 4 (0.3%) | 3 (0.3%) | 2 (0.3%) | 1 (0.3%) | 0 (0%) |
| **Visual Memory (Rey Complex Figure Test Immediate Recall)** | | | | | |
| Median [Q1, Q3] | 18.0 [13.5, 23.0] | 20.5 [15.0, 25.0] | 21.0 [16.0, 26.0] | 21.0 [16.5, 26.0] | 19.0 [16.5, 25.3] |
| [Min, Max] | [0, 34.0] | [0.500, 35.0] | [3.00, 36.0] | [3.00, 35.0] | [11.5, 32.0] |
| Missing | 19 (1.3%) | 15 (1.4%) | 13 (2.1%) | 5 (1.6%) | 2 (8.0%) |

| | | | | | |
|---|---|---|---|---|---|
| **Z-scale Cognitive Scores** | | | | | |
| **Global Cognition (Montreal Cognitive Assessment)** | | | | | |
| Median [Q1, Q3] | 0.0911 [-0.746, 0.510] | 0.0911 [-0.327, 0.928] | 0.510 [-0.327, 0.928] | 0.510 [-0.327, 0.928] | -0.327 [-0.327, 0.510] |
| [Min, Max] | [-4.09, 1.35] | [-4.51, 1.35] | [-6.60, 1.35] | [-3.67, 1.35] | [-2.00, 1.35] |
| Missing | 4 (0.3%) | 3 (0.3%) | 2 (0.3%) | 1 (0.3%) | 0 (0%) |
| **Visual Memory (Rey Complex Figure Test Immediate Recall)** | | | | | |
| Median [Q1, Q3] | -0.146 [-0.809, 0.590] | 0.222 [-0.588, 0.884] | 0.296 [-0.441, 1.03] | 0.296 [-0.367, 1.03] | 0.00110 [-0.367, 0.921] |
| [Min, Max] | [-2.80, 2.21] | [-2.72, 2.36] | [-2.35, 2.50] | [-2.35, 2.36] | [-1.10, 1.91] |
| Missing | 19 (1.3%) | 15 (1.4%) | 13 (2.1%) | 5 (1.6%) | 2 (8.0%) |
| **$PM_{2.5}$ Main Components and Trace Elements** | | | | | |
| **$NH_4^+$** | | | | | |
| Mean (SD) | 1.32 (0.225) | 1.12 (0.281) | 1.01 (0.224) | 0.795 (0.125) | 0.718 (0.0695) |
| Median [Q1, Q3] | 1.38 [1.19, 1.48] | 1.19 [0.858, 1.36] | 1.04 [0.805, 1.19] | 0.769 [0.720, 0.849] | 0.689 [0.674, 0.763] |
| [Min, Max] | [0.183, 1.92] | [0.143, 1.82] | [0.442, 1.61] | [0.425, 1.23] | [0.572, 0.886] |
| **$NO_3^-$** | | | | | |
| Mean (SD) | 0.795 (0.217) | 0.714 (0.181) | 0.674 (0.145) | 0.604 (0.0760) | 0.571 (0.0413) |
| Median [Q1, Q3] | 0.771 [0.697, 0.840] | 0.695 [0.610, 0.767] | 0.663 [0.598, 0.720] | 0.594 [0.570, 0.623] | 0.577 [0.567, 0.589] |
| [Min, Max] | [0.192, 2.59] | [0.325, 2.03] | [0.381, 2.06] | [0.396, 1.20] | [0.428, 0.623] |
| **$SO_4^{2-}$** | | | | | |
| Mean (SD) | 3.73 (0.679) | 3.11 (0.732) | 2.78 (0.481) | 2.32 (0.244) | 2.15 (0.0517) |
| Median [Q1, Q3] | 4.00 [3.19, 4.29] | 3.22 [2.41, 3.75] | 2.87 [2.33, 3.17] | 2.25 [2.16, 2.49] | 2.16 [2.13, 2.18] |
| [Min, Max] | [0.374, 4.78] | [0.333, 4.46] | [1.09, 3.90] | [1.08, 3.00] | [2.05, 2.26] |
| **OC** | | | | | |
| Mean (SD) | 2.69 (0.334) | 2.52 (0.320) | 2.47 (0.264) | 2.34 (0.182) | 2.30 (0.189) |
| Median [Q1, Q3] | 2.72 [2.52, 2.91] | 2.53 [2.34, 2.75] | 2.48 [2.31, 2.64] | 2.34 [2.25, 2.44] | 2.30 [2.21, 2.42] |
| [Min, Max] | [0.887, 4.05] | [0.853, 3.33] | [1.11, 3.61] | [1.45, 2.92] | [1.64, 2.51] |
| **EC** | | | | | |
| Mean (SD) | 0.770 (0.158) | 0.724 (0.161) | 0.698 (0.152) | 0.657 (0.129) | 0.669 (0.113) |
| Median [Q1, Q3] | 0.774 [0.663, 0.874] | 0.721 [0.610, 0.833] | 0.703 [0.589, 0.800] | 0.676 [0.571, 0.747] | 0.698 [0.633, 0.747] |
| [Min, Max] | [0.125, 1.60] | [0.146, 1.45] | [0.322, 1.34] | [0.328, 1.04] | [0.346, 0.820] |
| **Br** | | | | | |
| Mean (SD) | 3.21 (0.227) | 3.17 (0.221) | 3.13 (0.183) | 3.15 (0.177) | 3.20 (0.170) |

| | | | | | |
|---|---|---|---|---|---|
| Median [Q1, Q3] | 3.22 [3.10, 3.36] | 3.18 [3.05, 3.30] | 3.12 [3.01, 3.24] | 3.15 [3.03, 3.27] | 3.22 [3.06, 3.34] |
| [Min, Max] | [1.10, 3.98] | [0.766, 3.83] | [2.35, 4.11] | [2.27, 3.58] | [2.86, 3.53] |
| **Ca** | | | | | |
| Mean (SD) | 35.5 (6.72) | 33.7 (6.54) | 33.2 (6.47) | 31.4 (6.48) | 29.2 (1.34) |
| Median [Q1, Q3] | 34.1 [32.5, 36.3] | 32.7 [30.7, 34.9] | 32.4 [30.4, 34.6] | 30.4 [28.7, 32.5] | 29.0 [28.0, 30.1] |
| [Min, Max] | [23.6, 122] | [22.9, 120] | [23.7, 121] | [24.5, 121] | [27.1, 31.9] |
| **Cu** | | | | | |
| Mean (SD) | 3.75 (0.919) | 3.67 (0.946) | 3.64 (0.957) | 3.40 (0.831) | 3.37 (0.874) |
| Median [Q1, Q3] | 3.89 [3.33, 4.32] | 3.79 [3.19, 4.32] | 3.71 [3.10, 4.31] | 3.47 [3.06, 3.94] | 3.50 [2.97, 3.89] |
| [Min, Max] | [0.256, 7.95] | [0.433, 6.84] | [0.839, 6.70] | [0.780, 6.39] | [0.848, 5.22] |
| **Fe** | | | | | |
| Mean (SD) | 70.0 (12.5) | 68.5 (12.2) | 67.9 (12.2) | 66.4 (11.4) | 66.3 (9.77) |
| Median [Q1, Q3] | 69.5 [62.3, 77.0] | 67.9 [60.5, 75.8] | 67.7 [59.9, 74.7] | 67.4 [58.7, 73.2] | 69.6 [59.6, 72.7] |
| [Min, Max] | [22.6, 149] | [23.2, 144] | [36.5, 142] | [34.0, 140] | [40.1, 76.3] |
| **Pb** | | | | | |
| Mean (SD) | 2.54 (0.704) | 2.00 (0.553) | 1.71 (0.351) | 1.49 (0.218) | 1.36 (0.161) |
| Median [Q1, Q3] | 2.56 [1.94, 3.08] | 1.95 [1.52, 2.43] | 1.66 [1.44, 1.92] | 1.46 [1.34, 1.59] | 1.35 [1.27, 1.41] |
| [Min, Max] | [0.671, 5.27] | [0.673, 4.57] | [1.06, 3.48] | [1.05, 2.45] | [1.11, 1.81] |
| **Ni** | | | | | |
| Mean (SD) | 0.682 (0.211) | 0.607 (0.215) | 0.562 (0.188) | 0.482 (0.119) | 0.451 (0.0609) |
| Median [Q1, Q3] | 0.678 [0.599, 0.748] | 0.600 [0.488, 0.704] | 0.556 [0.466, 0.652] | 0.480 [0.432, 0.522] | 0.441 [0.412, 0.514] |
| [Min, Max] | [0.0422, 5.39] | [0.0482, 5.07] | [0.100, 3.99] | [0.0912, 1.98] | [0.325, 0.536] |
| **K** | | | | | |
| Mean (SD) | 64.7 (4.60) | 63.3 (4.73) | 62.4 (4.29) | 61.2 (3.82) | 59.9 (2.46) |
| Median [Q1, Q3] | 64.7 [62.5, 66.9] | 63.1 [60.8, 66.1] | 62.5 [60.4, 64.3] | 61.1 [59.4, 62.6] | 59.9 [58.6, 61.5] |
| [Min, Max] | [33.7, 120] | [32.5, 110] | [41.1, 111] | [48.3, 103] | [52.1, 64.0] |
| **Si** | | | | | |
| Mean (SD) | 107 (14.2) | 102 (13.7) | 102 (13.8) | 97.2 (14.7) | 95.9 (8.67) |
| Median [Q1, Q3] | 107 [102, 112] | 102 [95.3, 107] | 101 [94.8, 107] | 95.3 [90.3, 101] | 94.6 [91.0, 97.3] |
| [Min, Max] | [48.0, 315] | [47.3, 303] | [49.0, 310] | [67.2, 297] | [85.5, 126] |
| **V** | | | | | |
| Mean (SD) | 1.03 (0.423) | 0.733 (0.391) | 0.510 (0.210) | 0.372 (0.0977) | 0.358 (0.0348) |
| Median [Q1, Q3] | 1.16 [0.696, 1.28] | 0.693 [0.369, 1.02] | 0.442 [0.360, 0.640] | 0.355 [0.335, 0.379] | 0.345 [0.337, 0.369] |
| [Min, Max] | [0.0583, 4.20] | [0.0860, 3.59] | [0.275, 2.12] | [0.277, 1.26] | [0.301, 0.446] |

| | | | | | |
|---|---|---|---|---|---|
| **Zn** | | | | | |
| Mean (SD) | 9.25 (2.15) | 8.47 (2.00) | 8.05 (1.77) | 7.59 (1.45) | 7.34 (1.63) |
| Median [Q1, Q3] | 9.16 [8.04, 10.5] | 8.37 [7.16, 9.68] | 7.88 [7.02, 9.20] | 7.44 [6.80, 8.66] | 7.30 [6.67, 8.47] |
| [Min, Max] | [2.00, 27.8] | [1.91, 25.9] | [2.26, 20.1] | [2.91, 13.9] | [2.61, 10.2] |

* Concentrations of the five $PM_{2.5}$ major components ($NH_4^+$, $NO_3^-$, $SO_4^{2-}$, OC, and EC) are expressed in micrograms per cubic meter ($\mu g/m^3$), whereas trace element concentrations are expressed in nanograms per cubic meter ($ng/m^3$). All air pollution variables represent 5-year average exposures assessed within a 10-year exposure window preceding cognitive testing

** ADI = Area Deprivation Index; $PM_{2.5}$ = fine particulate matter with diameters that are generally 2.5 micrometers and smaller

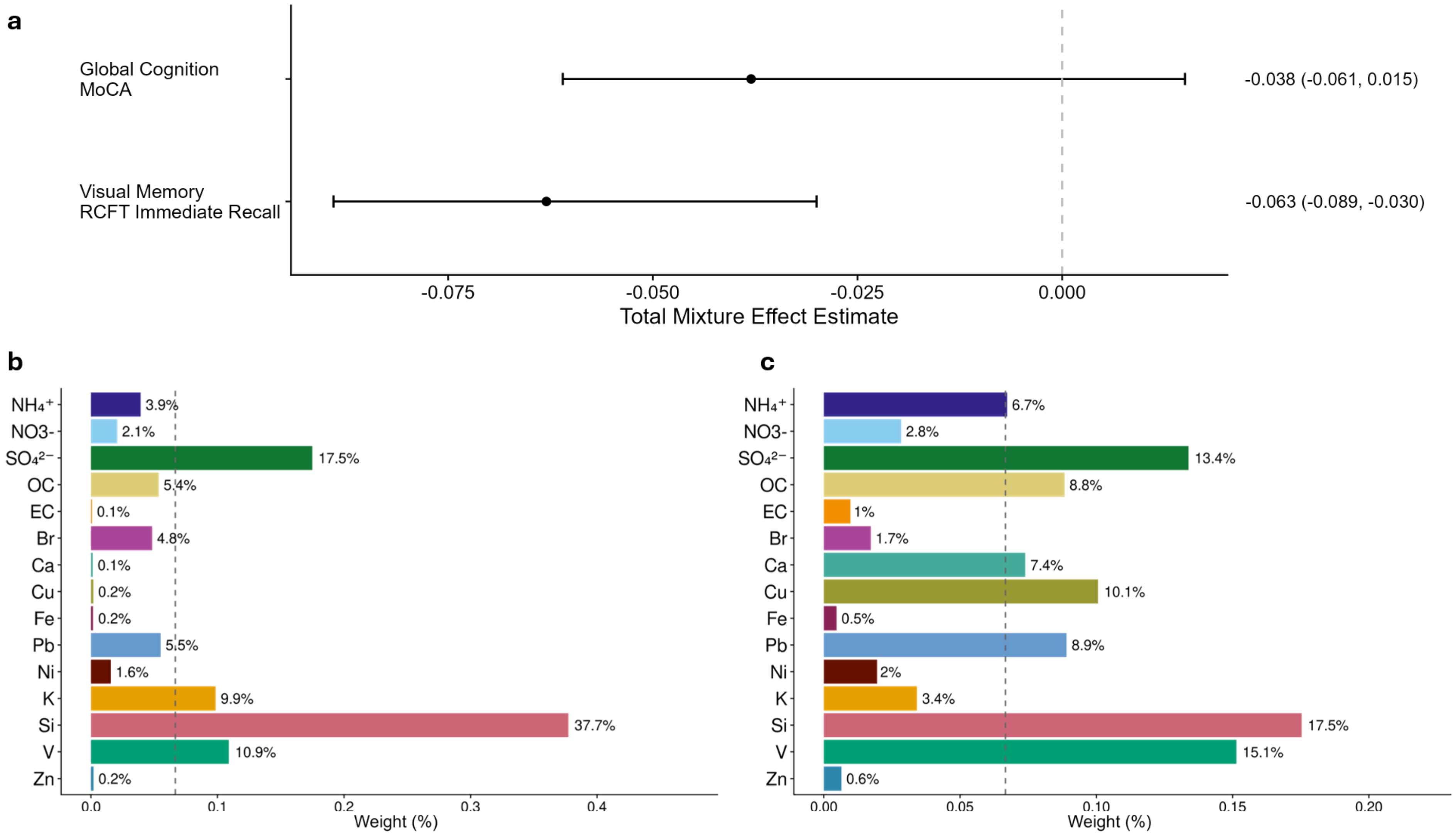



**Figure S9. Mixture effect of $PM_{2.5}$ components and trace elements on cognitive scores using a weighted quantile sum (WQS) regression model, restricting to 1487 people with LexisNexis records.** (a) Forest plot of total mixture effect estimates for $PM_{2.5}$ components and trace elements on cognitive outcomes; WQS weight bar plots representing the proportion contributed to the total effect by each component for (b) global cognition (MoCA; 3,528 records from 1,490 EHBS participants and (c) visual memory (RCFT IR; 3,484 records from 1,485 EHBS participants). All associations were estimated using WQS regression, adjusting for sex, race, age, ethnicity, educational level, national ADI rank, and whether the visit was the participant's first**,** with a random intercept for individua. All WQS models were fitted using repeated holdout validation (rh = 100) with 100 bootstrap samples (b = 100). The dashed line indicates the WQS statistical significance threshold (0.067), defined as the reciprocal of the number of mixture components. Mixture variables were categorized into quintiles ($q = 5$) for WQS, so the total effect is interpreted as standard deviation increase in the outcome per quintile increase in all exposures simultaneously. All air pollution variables represent 5-year average exposure window assessed 10 years prior to cognitive testing. $PM_{2.5}$ = fine particulate matter with a diameter of 2.5 micrometers and smaller; EHBS = Emory Healthy Brain Study; WQS = Weighted Quantile Sum; MoCA = Montreal Cognitive Assessment; RCFT IR= Rey Complex Figure Test Immediate Recall

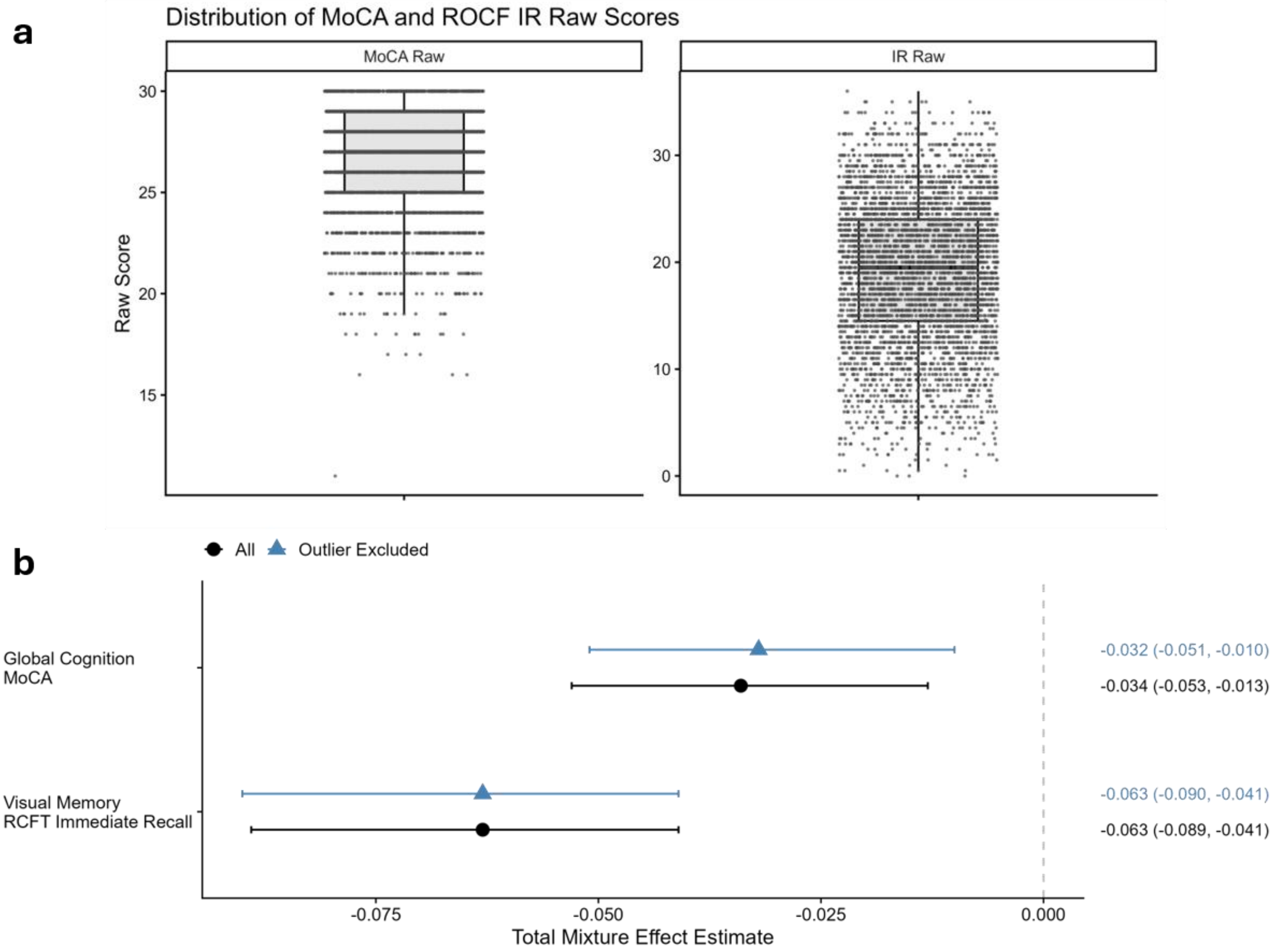


**Figure S10. Sensitivity Analysis excluding cognitive outcome outliers.** (a) Box and whisker plot and (b) forest plot of total mixture effect estimates from WQS model after excluding outliers in global cognition (MoCA; 4,294 records from 2,032 EHBS participants) and visual memory (RCFT IR; 4,258 records from 2,032 EHBS participants). All associations were estimated using WQS regression, adjusting for sex, race, age, ethnicity, educational level, national ADI rank, and whether the visit was the participant's first, with a random intercept for individua. All WQS models were fitted using repeated holdout validation ($rh = 100$) with 100 bootstrap samples ($b = 100$). The dashed line indicates the null value (zero); associations were considered statistically significant when the 95% confidence intervals did not include zero. Mixture variables were categorized into quintiles ($q = 5$)

for WQS, so the total effect is interpreted as standard deviation increase in the outcome per quintile increase in all exposures simultaneously. All air pollution variables represent 5-year average exposure window assessed 10 years prior to cognitive testing. EHBS = Emory Healthy Brain Study; WQS = Weighted Quantile Sum; MoCA = Montreal Cognitive Assessment; RCFT IR= Rey Complex Figure Test Immediate R
